# Cardiovascular risk factors differentially relate to structure and perfusion of the brain

**DOI:** 10.64898/2026.12.27.26371544

**Authors:** Lindsay C. Hanford, Marziye Eshghi

## Abstract

Vascular architecture may explain regional vulnerability in brain aging. We examined associations of blood pressure (BP), body mass index (BMI), and socioeconomic status (SES) with brain structure and hemodynamics across cortical regions ordered proximal-to-distal along anterior and posterior cerebral arteries. This cross-sectional study included 654 healthy adults aged 36–89 years from the Human Connectome Project-Aging. Structural MRI assessed tissue volume and cortical thickness; arterial spin labelling assessed cerebral blood flow (CBF) and arterial transit time (ATT). Hypertension, versus normal BP, was associated with lower CBF in both arterial territories. Overweight and obesity were associated with longer ATT, and lower CBF in selected cortical regions. High SES was associated with more favorable age-related CBF. Along the anterior cerebral artery, CBF differences between Stage 2 and normal BP groups increased proximodistally. This pattern was less consistent in posterior branches. Longitudinal studies are needed to establish temporal ordering and clinical relevance.

## Introduction

Brain aging is not spatially uniform ^1–3^. Across adulthood, some brain regions exhibit earlier or steeper age-related differences in cortical thickness, tissue volume, cerebral blood flow (CBF), and vascular dynamics than others ^4,5^. Identifying the biological principles that organize this regional vulnerability is essential for understanding why brain aging varies across individuals and for recognizing potentially modifiable pathways to later-life cognitive and neurological impairment. Although structural and perfusion changes accompanying aging have been extensively characterized, the extent to which vascular anatomy helps explain their regional distribution remains incompletely understood.

Vascular architecture may provide an anatomical framework for understanding regional brain vulnerability. The brain depends on continuous, tightly regulated delivery of oxygen and metabolic substrates. Consequently, regional differences in arterial supply, collateral circulation, and vascular regulation may influence the capacity to maintain tissue perfusion across adulthood. Vascular endothelial dysfunction, arterial stiffening, and impaired angiogenic responses are implicated in neural vulnerability and may contribute to structural and functional brain alterations with aging ^6–9^. Cardiovascular and metabolic risk may further amplify these processes through cumulative effects on vascular integrity, cerebral perfusion, and brain connectivity, potentially preceding overt cognitive impairment ^10–13^. Yet, despite this strong biological rationale, the extent to which the spatial pattern of brain aging aligns with the brain’s arterial supply architecture, and whether systematic measures of cardiovascular risk - such as blood pressure – further drive associated with patterns of vascular vulnerability across the cortex remain unexplored.

Arterial flow territories are regions supplied by the anterior, middle, and posterior cerebral arteries, each of which has distinct vascular anatomy and perfusion characteristics ^10–15^. These territories, therefore, offer a biologically meaningful framework for testing whether the distribution of brain vulnerability follows patterns of arterial supply. In recent work, we demonstrated that age-related structural differences aligned with vascular topology, and found that regions supplied by the anterior cerebral artery may show greater age-related vulnerability than regions supplied by the posterior cerebral artery ^16^. These findings motivate examining whether key cardiovascular risk factors are associated with structural and hemodynamic measures in vascularly vulnerable regions. A related question is, within a flow territory, whether these risk associations are stronger in regions positioned furthest (i.e. more distally) along an arterial branch. Anatomical ordering provides an approximation of vascular organization; actual vascular path length, blood-arrival timing, and perfusion reserve require direct assessment. Thus, greater distal susceptibility represents a hypothesis to be evaluated, as we have done here, rather than an established consequence of regional position.

Multimodal MRI offers an opportunity to evaluate these questions across complementary markers of brain integrity and vascular physiology. Structural MRI provides measures of cortical thickness and tissue volume, which capture macrostructural variation associated with aging and disease ^17,18^. Arterial spin labeling (ASL) imaging provides quantitative measures of CBF and arterial transit time (ATT), which characterize complementary aspects of cerebral hemodynamics ^19–25^. CBF quantifies the volume of blood delivered to a given tissue (ml/100g/min), while ATT estimates the time required for labeled arterial blood to reach a given tissue (s). Differences in arterial arrival timing do not necessarily correspond to equivalent differences in resting tissue perfusion, making their joint assessment valuable for interpreting vascular physiology. Previous work has reported global and regional age-related reductions in tissue volume and cortical thickness ^17,18,26–35^, reductions in CBF ^5,36–41^, and increases in ATT ^25,42,43^. Prior HCP-A analyses have also linked mean arterial pressure to global and regional CBF and identified age-related variation in the spatial pattern of these associations ^42^. An important extension of this work is to determine how cardiovascular and socioeconomic factors relate to structural measures, CBF, and ATT within a common arterial-topography framework.

Blood pressure (BP), body mass index (BMI), and socioeconomic status (SES) represent complementary, but noninterchangeable dimensions of cardiovascular exposure and social conditions relevant to brain health. Elevated BP can impose hemodynamic stress and when sustained, can promote arterial stiffening and cerebral small-vessel injury, thereby compromising regional vascular architecture and potentially altering cerebral perfusion long term ^44–47^. Higher BMI indexes greater adiposity-related metabolic, inflammatory, and vascular burden at the population level, although it does not directly quantify body-fat distribution or cardiometabolic risk in an individual ^48–51^. SES is a key social determinant of health that shapes cardiovascular-risk exposures through access to preventive and high-quality health care, material and health-promoting resources, and cumulative psychosocial and environmental stressors ^52,53^. Higher cardiovascular risk and poorer cardiovascular health are associated with increased mortality, frailty, disability, chronic disease, and other adverse health outcomes ^8,9,54–58^. Lower SES is also associated with higher morbidity, reduced life expectancy, poorer health outcomes, and greater cardiovascular risk ^52,59–61^, despite no direct biological pathway. Some prior studies have linked BP, adiposity, and socioeconomic disadvantage to regional brain measures and brain aging ^62–65^. Although these factors frequently co-occur, they should not be assumed to have equivalent relationships with brain aging. Examining each factor within the same cohort and imaging framework allows characterization of where their structural and hemodynamic association patterns converge or differ.

The present study addresses two related questions by characterizing the associations of cardiovascular risk factors - BP, BMI, and SES - across structural and hemodynamic measures, and examining whether their associations with brain measures are consistent with hypothesized distal vulnerability. Using cross-sectional data from 654 healthy adults aged 36–89 years in the Lifespan Human Connectome Project in Aging, we examined global tissue measures and atlas-defined cortical regions anatomically ordered along three arterial branches spanning anterior and posterior cerebral arterial territories. We evaluated estimates of structure (through measures of volume and thickness), as well as hemodynamics (through measures of CBF and ATT) to better characterize vascular risk factor associations using measures of brain structure and perfusion organized by vascular architecture (i.e. along each arterial branch).

We hypothesized that higher BP, higher BMI, and lower SES would be associated with less favorable structural and hemodynamic brain measures, although the pattern of association may differ across these risk dimensions. We further hypothesized that associations would be stronger in regions positioned more distally along arterial branches, operationalized here by comparing regional patterns from proximal to distal regions along each branch with the expectation that distal regions (i.e. “later-supplied” regions) would be more impacted. Finally, we tested whether cross-sectional associations between age and regional structural or hemodynamic measures differed across BP, BMI, and SES groups. By integrating structural MRI and ASL-derived measures within an arterial-topography framework, this study aims to clarify how cardiovascular and socioeconomic factors may relate to regionally specific patterns of brain vulnerability across adulthood.

## Methods

### Participants

This study made use data from the Lifespan Human Connectome Project in Aging (HCP-A) dataset, which is available for download (https://balsa.wustl.edu/). Our subsample included 654 healthy adults between 36-89 years of age who participated in the collection of both T1-weighted and ASL images (details have been reported previously ^16^). An additional seven participants were excluded from all BP-related analyses (n=649), as either the diastolic or systolic reading was missing. Height and weight information required to calculate BMI was missing for two participants, which excluded them from all BMI-related analyses (n=654). Similarly, two participants were missing socioeconomic information and were excluded from SES-related analyses (n=654). Demographic, cardiovascular risk and socioeconomic information for our HCP-A subsample is provided in Table 1.

**Table 1.** HCP Aging cohort age and sex distributions of blood pressure, body mass, and socioeconomic risk factors.

|  | **BP Category** <sup>\* ^</sup> |  |  |  | **BMI Category** <sup>\*</sup> |  |  | **SES Category** |  |  |
|  | **N** | **E** | **S1** | **S2** | **N** | **Ov** | **Ob** | **L** | **M** | **H** |
|---|---|---|---|---|---|---|---|---|---|---|
| Size (n) | 164 | 86 | 206 | 193 | 253 | 246 | 155 | 164 | 246 | 244 |
| Age (Mean +/- SD) | 54.1 (14.7) | 59.9 (14.9) | 58.3 (14.1) | 65.9 (14.0) | 61.3 (15.6) | 60.5 (14.6) | 55.6 (13.8) | 60.2 (14.0) | 57.4 (15.1) | 60.7 (15.6) |
| Sex (% Female) | 69 | 59 | 49 | 50 | 61 | 50 | 56 | 53 | 61 | 56 |

BP, Blood pressure; BMI, Body Mass Index; SES, Socioeconomic status. BP categories include: N, Normal; E,Elevated; S1, Stage 1 Hypertension; S2, Stage 2 Hypertension. BMI categories include: N, Normal; Ov, Overweight; Ob, Obese. SES categories include: L, Low; M, Medium; H, High.
<sup>\*</sup> Significant difference in age between groups; <sup>^</sup> Significant difference in sex between groups

### Cardiovascular Risk

Cardiovascular risk was assessed using blood pressure (BP), body mass index (BMI), and socioeconomic status (SES). Blood pressure was assessed at rest by taking readings of systolic and diastolic pressure from a seated position. The America Heart Association criteria was used to translate blood pressure reads into cardiovascular health or risk groups, where: systolic < 120 mm Hg and diastolic < 80 mm Hg is considered “Normal”, systolic between 120-129 mm Hg and diastolic <80 mm Hg is considered “Elevated”, systolic 130-139 mm Hg or diastolic between 80-89 mm Hg is considered “Stage 1” hypertension, and systolic ≥140 mm Hg or diastolic ≥90 mm Hg is considered “Stage 2” hypertension ^66^. Second, body mass index was calculated by dividing participant weight by their height squared (kg/m^2^). These BMI values were used to classify participants as: as “Normal” weight if BMI was <25%, “overweight” if BMI was 25-29%, and as “obese” if BMI was ≥30% ^67^. And finally, participants were classified as having “low”, “middle”, or “high” SES based on state level standards.

### Data Acquisition and Preprocessing

Whole-brain T1-, T2-weighted MRI images and pseudo-continuous ASL (PCASL) images acquired using 32-channel head coil and 3-Tesla Siemens Prisma scanners across four sites. Details on the HCP-Aging imaging acquisitions protocols have been described previously ^68–73^, and pulse sequences available for distribution at http://protocols.humanconnectome.org/lifespan/.

Structural images were preprocessed using HCP-A’s minimal processing pipeline ^69–71,74^, which made use of FreeSurfer’s Imaging Suite (v6.0.0; https://freesurfer.net/) for estimating structural brain measures of volume and thickness. To summarize, T1- and T2-weighted images were refaced, and corrected for gradient-field distortions, bias-field distortions, and readout-related distortions. Cortical gray matter (GM), white matter (WM), subcortical gray matter (sGM), segmented using this pipeline ^75^, where used to assess global tissue types. Next, cortical surfaces were reconstructed into a 3D representation (including ∼ 30 000 vertices per hemisphere) ^76^. Regional cortical thickness measures were estimated as the shortest distance between two points (or vertices) from the outer pial surface to the gray/white matter surfaces.

ASL images were preprocessed to obtain regional estimates of Arterial Transit Time (ATT) and Cerebral Blood Flow (CBF) using a pipeline described previously ^25,43^. ASL images were corrected for susceptibility distortion, using the spin echo EPI data and TopUp from FSL ^77,78^, and in-house routines were used to perform motion correction. Control and labelled images were pair-wise subtracted and averaged for each post labeling delay, and finally normalized. Correction for partial volume effects was performed using PET Surfer ^79^. ATT values were calculated on a voxel-wise basis through a two-stage normalized cross-correlation approach described and validated previously ^25^. Similarly, CBF values were calculated using a two-compartment model described previously ^25,42,43,80^

The Desikan-Killiany parcellation ^81^ was used across imaging modalities to compare regional estimates along three arterial branches. Specifically, regions supplied by the anterior cerebral artery (in proximal to distal order) were represented by rostral Anterior Cingulate Cortex (rACC), caudal Anterior Cingulate Cortex (cACC), Posterior Cingular Cortex (PCC), and Isthmus Cingulate Cortex (ICC). Regions supplied by the posterior cerebral artery form two branches, (1) one along the inferior medial surface of the brain and includes the Entorhinal Cortex (EC), Parahippocampal Gyrus (PHG), Fusiform Gyrus (FG), and Inferior Temporal Gyrus (ITG), and the second branch along the posterior lateral surface of the brain and includes the Lingual Gyrus (LG), PeriCALcarine Sulcus (CAL), Cuneus (CUN), and Lateral Occipital Cortex (LOC).

### Statistical Analyses

All statistical analyses were performed in R https://www.r-project.org/(version 4.6.1; https://www.r-project.org/), utilizing packages including *plyr* for data organization, *lme4*, *emmeans* for statistical regression modelling, and *ggplot2* for visualizations.

To remove differences driven by head size, all volume-based and ASL-based estimates were adjusted using estimated Total Intracranial Volume (eTIV). After development, head size (or eTIV) does not change within an individual across the lifespan, and therefore provides a valuable anchor or benchmark to compare with age-related change ^82^. Unfortunately, as we reported previously, eTIV across the HCP-A cohort was negatively correlated with age ^16,35^. Using Freesurfer’s atlas transform error score, we removed this correlation to create an adjusted measure of eTIV ^16,35^ allowing our results of age-related change to better reflect within person trajectories across the lifespan.

To compare cardiovascular risk , and whether age associations differed across cardiovascular risk, three separate linear mixed effects regression models (i.e. one for each risk factor – BP, BMI, SES) for each regional measure was defined using the formula below:

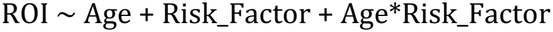

Age was mean centered for interpretability, so that group comparisons reflected differences at the mean age. Significant age by risk interactions are meant to reflect differences in age-associations between risk groups. When appropriate, beta values, 95% confidence intervals and raw p-values have been reported. The results were described as nominal or trend level if p was <0.1 and >0.0167, and significant if p<0.0167 based on Bonferroni correction (i.e. 0.05/3 tests). As the reference group, for BP-related comparisons, the “Normal” BP group was selected, for BMI comparisons the “Normal” BMI group was selected, and for SES-related comparisons the “high” SES group was used.

## Results

Cardiovascular risk was classified across the HCP-Aging sample, using blood pressure (BP), body mass index (BMI), and socioeconomic status (SES) risk factors as three separate indices (see Table 1 for details). Ordered by worsening risk, 164 participants (age = 54.1 ± 14.7 years, sex = 69% female) met criteria for normal BP, 86 participants met criteria for Elevated BP (59.9 ± 14.9 years, 59% female), 206 participants with Stage 1 hypertension (58.3 ± 14.1 years, 49% female), and 193 participants with Stage 2 hypertension (65.9 ± 14.0 years, 50% female). BP risk groups differed in age (F=21.2, p<0.0001) and sex (X^2^=18.6, p=0.0003), such that participants were more likely to be older and male in higher risk groups. Categorized by BMI, 253 participants met criteria for normal BMI (61.3 ± 15.6 years, 61% female), 246 participants were overweight (60.5 ± 14.6 years, 50% female), and 155 participants met criteria for obesity (55.6 ± 13.8 years, 56% female). BMI risk groups differed in age, such that heavier individuals tended to be younger (F=8.5, p=0.0003). Sex did not differ between groups (X^2^=5.1, p=0.08). By SES, 244 participants reported high SES (60.7 ± 15.6 years, 56% female), 246 participants reported having middle SES (57.4 ± 15.1 years, 61% female), and 164 participants reported having low SES (60.2 ± 14.0 years, 53% female). No differences in age or sex were found between SES groups.

All Figures display cardiovascular risk factors by column: BP in the first column, BMI in the middle column, and SES in the last column. Global tissue types, and regions along anterior and posterior branches are displayed by row. Supplementary Tables 1-3 provide all statistics for BP, BMI and SES with estimates and age associations, respectively, and all age associations by cardiovascular risk factor are displayed in Supplementary Figures 1-12.

### Cardiovascular risk and global tissues

Stage 2 hypertension was associated with reduced gray matter volume (GMV: β=-6.728, 95% CI [-12.920, -0.536], p=0.033) compared to those with normal BP, however these results did not withstand correction for multiple comparisons (p<0.0167) (Fig 1A). Differences in white matter or subcortical gray matter volume based on blood pressure category were not statistically significant. Age associations with BP category can be found in Supp. Fig. 1A. GMV, WMV and sGMV all showed a robust negative association with age (p<0.0001); the estimated age slopes were -1.805, -1.256, and -0.163 cm^3^ per year, respectively. No significant age-by-BP interactions were found for GMV. An age-by-BP interaction between Normal-BP and Stage 2 hypertension groups was found for WMV (β=-0.450, 95% CI [-0.867, -0.033], p=0.035); however, this result did not survive correction for multiple comparisons. Estimated age slopes of WMV for Normal, Elevated, Stage 1, and Stage 2 groups were −1.256, −1.198, −1.348, and −1.706 cm^3^ per year, respectively. For sGMV, a near trend-level age-by-BP interaction was found for Stage 2 hypertension (β=−0.044, 95% CI [−0.0892, 0.0006], p=0.053), and a trend-level interaction for Stage 1 hypertension (β=−0.044, 95% CI [−0.088, −0.0002], p=0.049) compared to those with normal BP; however, neither survived correction for multiple comparisons. Estimated age slopes of sGMV for Normal, Elevated, Stage 1, and Stage 2 groups were −0.163, −0.161, −0.208, and −0.208 cm^3^ per year, respectively.

**Fig. 1.**
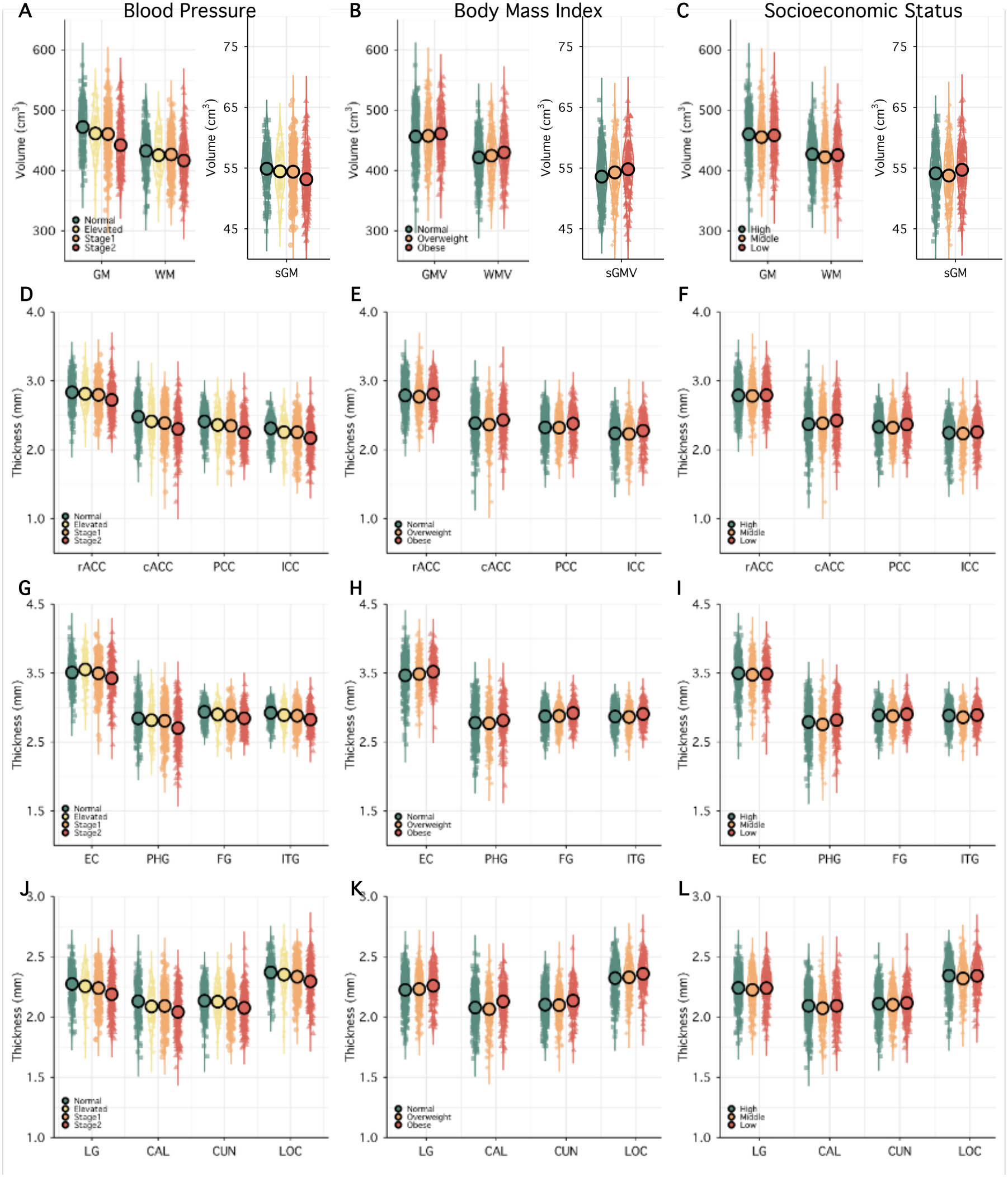
Blood pressure, body mass index and socioeconomic risk factor associations with MRI-based measures of brain structure. Cardiovascular risk factors of blood pressure, body mass index and socioeconomic status are displayed by column. The first row shows global cortical gray matter (GM), white matter (WM), and subcortical gray matter (sGM)(A,B,C). The second row displays regions supplied along the anterior cerebral artery, including rostral anterior cingulate (rACC), caudal anterior cingulate (cACC), posterior cingulate (PCC), and isthmus cingulate cortical (ICC)(D,E,F). The third and fourth row display regions along two branches of the posterior cerebral artery, and include fusiform gyrus (FG), and parahippocampal gyrus (PHG), entorhinal cortex (EC), and inferior temporal gyrus (ITG)(G,H,I), as well as lingual gyrus (LG), and pericalcarine sulcus (CAL), cuneus (CUN), and lateral occipital cortical (LOC)(J,K,I), respectively. Volumes have been adjusted for differences in head size. Each plot displays the association between MRI-based measure of brain structure and cardiovascular risk category.

Obesity was associated with reduced GMV (β=-6.489, 95% CI [-12.161, -0.817], p=0.025), and overweight participants showed increased sGMV (β=0.559, 95% CI [0.015, 1.103], p=0.044) compared to those with normal BMI (Fig. 1B). However, no BMI effects on GMV, WMV, or sGMV survived correction for multiple comparisons, and no significant age-by-BMI interactions were found (Supp. Fig. 1B).

Middle SES was associated with nominal reductions in GMV (β=-4.151, 95% CI [-9.045, 0.743], p=0.096), and low SES with significant reductions in GMV (β=-7.677, 95% CI [-13.177, -2.177], p=0.006) compared to those with high SES (Fig. 1C). Differences in WMV or sGMV based on SES were not statistically significant, and no significant age-by-SES interactions were found (Supp. Fig. 1C).

### Cardiovascular risk and regional thickness along the anterior cerebral artery

Differences in thickness based on blood pressure category of regions along the anterior cerebral artery (i.e. rACC, cACC, PCC and ICC) did not survive correction for multiple comparisons (Fig. 1D). However, all showed a strong association with age; the estimated age slopes were -0.005, -0.010, -0.009, and -0.007 mm per year, respectively (Supp. Fig. 2A). Age-by-BP interactions were not found for rACC or cACC. A nominally significant age-by-BP interaction was observed for PCC thickness with Stage 1 hypertension (β=-0.002, 95% CI [-0.005, -0.0002], p=0.030) compared to those with normal BP; however, this did not survive correction for multiple comparisons. A significant interaction was observed with Stage 2 hypertension (β=-0.003, 95% CI [-0.0051, -0.0006], p=0.013) both compared to those with normal BP. ICC thickness also showed a nominally significant age-by-BP interaction with Stage 1 hypertension (β=-0.003, 95% CI [-0.0055, -0.0005], p=0.019), and a significant interaction with Stage 2 hypertension (β=-0.004, 95% CI [-0.0061, -0.0009], p=0.007). In both cases, the reference group was normal BP. Estimated age slopes of Normal, Elevated, Stage 1, and Stage 2 groups for the PCC were -0.009, -0.010, -0.011, and -0.012, and for the ICC were -0.007, -0.009, -0.010, and -0.010 mm per year, respectively.

**Fig. 2.**
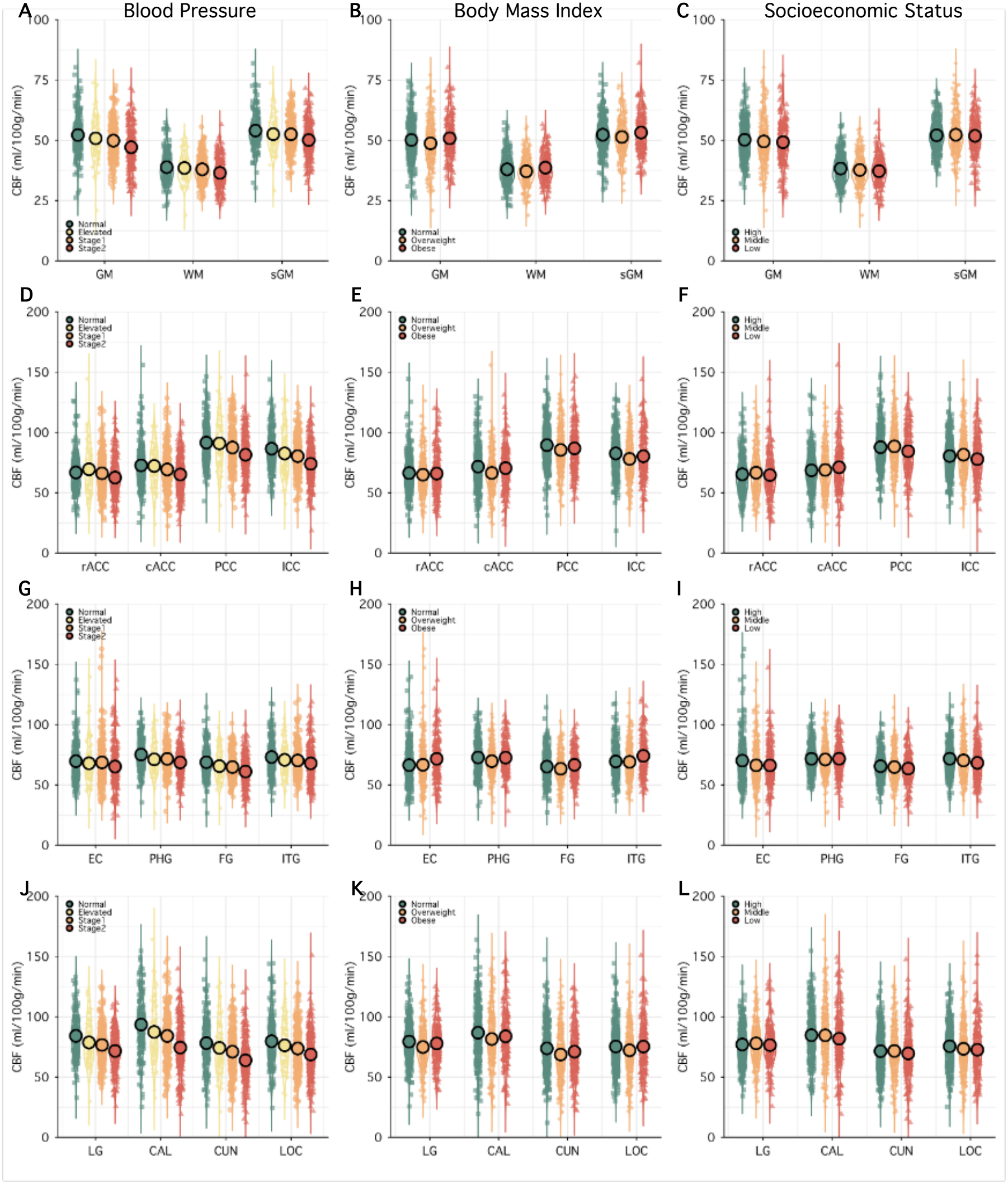
Blood pressure, body mass index and socioeconomic risk factor associations with ASL-based measures of cerebral blood flow. Where column displays cardiovascular risk factors of blood pressure, body mass index and socioeconomic status. The first row shows global cortical gray matter (GM), white matter (WM), subcortical gray matter (sGM)(A,B,C). The second row displays regions supplied along the anterior cerebral artery (D,E,F), the third (G,H,I) and fourth (J,K,L) row displays regions along the posterior cerebral artery (regional acronyms can be found in methods and legend of Fig. 1). Estimates of CBF have been adjusted for differences head size. Each plot displays the association between CBF-based measures of brain perfusion and risk category.

No BMI main effects were found (Fig. 1E). However, a significant age-by-BMI interaction was found for cACC between Normal-BMI and Overweight groups (β=0.003, 95% CI [0.001, 0.006], p=0.013) (Supp. Fig. 2B).

No SES effects survived correction for multiple comparisons (Fig. 1F), and no age-by-SES interactions were found (Supp. Fig. 2C).

### Cardiovascular risk and regional thickness along the posterior cerebral artery

Differences in thickness based on BP category of regions along the inferior branch of the posterior cerebral artery (i.e. EC, PHG, FG and ITG) are displayed in Fig. 1G. Elevated BP was associated with increased thickness in the EC (β=0.081, 95% CI [0.022, 0.140], p=0.007), and Stage 1 hypertension with reduced thickness in the FG (β=-0.032, 95% CI [-0.057, -0.008], p=0.010) compared to those with normal BP. All regions showed a negative association with age (p<0.0001), the estimated age slopes were -0.006, -0.005, -0.006, and -0.005 mm per year, respectively (Supp. Fig. 3A). A trend-level age-by-BP interactions was found between Normal-BP and Stage 2 hypertension groups for EC (β=-0.003, 95% CI [-0.0066, -0.0002], p=0.036), and significant interactions were observed for PHG (β=-0.005, 95% CI [-0.009, -0.002], p=0.005), FG (β=-0.003, 95% CI [-0.004, -0.001], p=0.001), and for ITG thickness (β=-0.002, 95% CI [-0.0039, -0.0006], p=0.009). Estimated age slopes of Normal, Elevated, Stage 1, and Stage 2 groups for the EC were -0.006, -0.005, -0.007, and -0.010 mm per year. For PHG thickness they were −0.005, −0.004, −0.009, and −0.011, for FG they were -0.006, -0.005, -0.007, and -0.009, and for ITG were -0.005, -0.005, -0.007 and -0.008 mm per year, respectively. No BMI or SES effects (Fig. 1H & I), and no age-by-BMI or age-by-SES interactions survived correction for multiple comparisons (Supp. Fig. 3B & C).

**Fig. 3.**
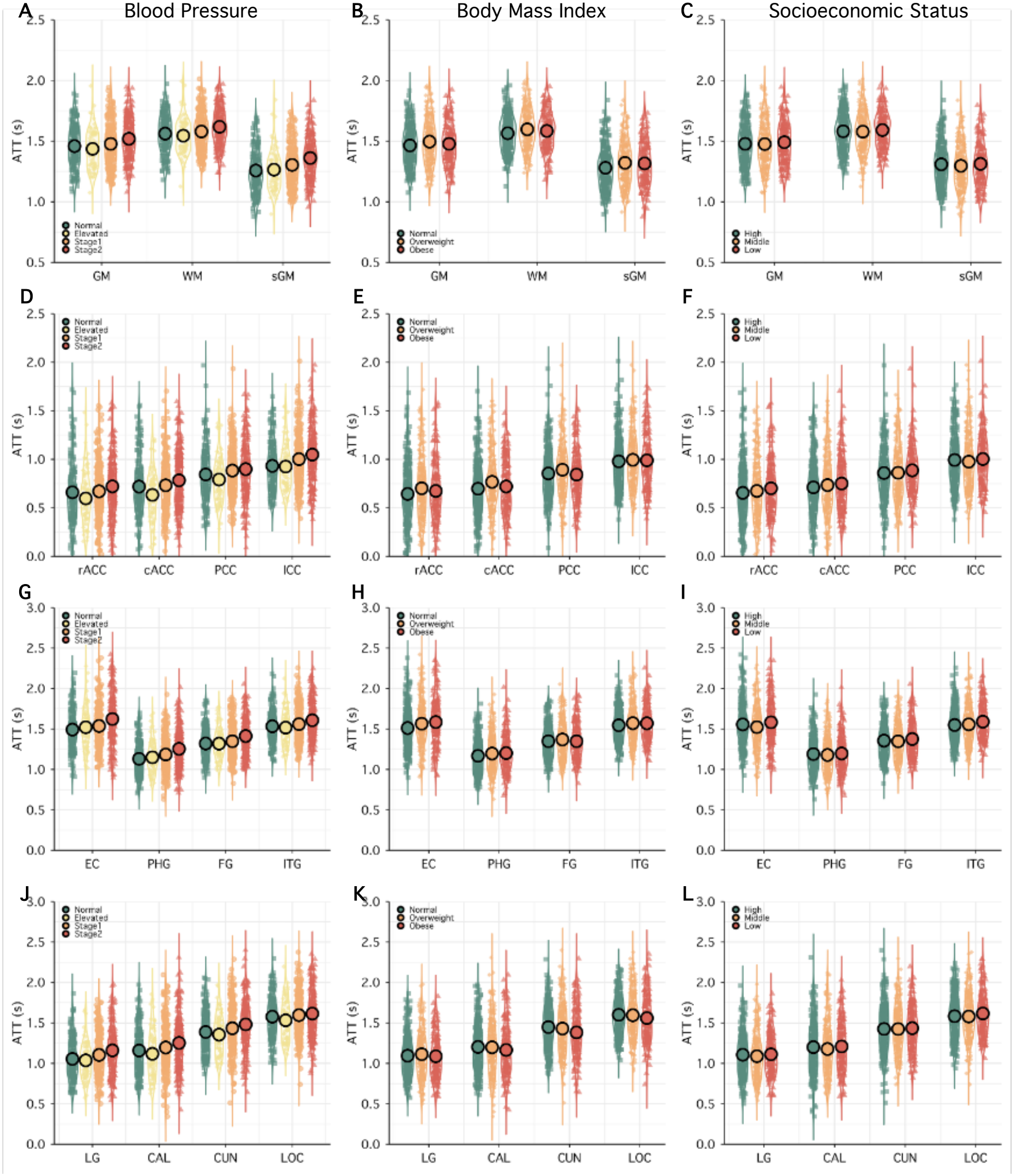
Blood pressure, body mass index and socioeconimc risk factors associations with ASL-based measures of arterial transit time. Where column displays cardiovascular risk factors of blood pressure, body mass index and socioeconomic status. The first row shows global cortical gray matter (GM), white matter (WM), subcortical gray matter (sGM)(A,B,C). The second row displays regions supplied along the anterior cerebral artery (D,E,F), the third (G,H,I) and fourth (J,K,L) row displays regions along the posterior cerebral artery (regional acronyms can be found in methods and legend of Fig. 1). Estimates have been adjusted for differences in head size. Each plot displays the association between ATT-based measures of brain perfusion and risk category.

Differences in thickness based on BP category of regions along the posterior branch of the posterior cerebral artery (i.e. LG, CAL, CUN and LOC) were not statistically significant (Fig. 1J). All showed a negative association with age (p<0.0001), the estimated age slopes were -0.005, -0.006, -0.005, and -0.005 mm per year, respectively (Supp. Fig. 4A). Trend-level age-by-BP interactions between Normal-BP and Stage 2 hypertension groups were found for CAL thickness (β=-0.002, 95% CI [-0.004, 0.000], p=0.048), and a significant interaction was observed for LOC thickness (β=-0.002, 95% CI [-0.0041, -0.0008], p=0.005). Estimated age slopes for the Normal, Elevated, Stage 1, and Stage 2 groups for LG were -0.005, -0.004, -0.006, and -0.007 mm per year, for CAL were -0.006, -0.005, -0.007, and -0.008, and for LOC thickness were -0.004, -0.005, -0.005, and -0.007 mm per year, respectively. No BMI or SES effects were found (Fig. 1K & L), and no age-by-BMI or age-by-SES interactions survived correction for multiple comparisons (Supp. Fig. 4B & C).

### Cardiovascular risk and cerebral blood flow in global tissues

Stage 2 hypertension was associated with reduced GM CBF (β=-2.392, 95% CI [-4.241, -0.543], p=0.011) compared to those with normal BP (Fig. 2A). No differences in WM CBF were seen. Differences in sGM CBF (β=-1.680, 95% CI [-3.240, -0.120], p=0.035) were observed in participants with Stage 2 hypertension, but this finding did not survive correction for multiple comparisons. GM, WM and sGM all showed a negative association with age (GM and sGM, p<0.0001; WM, p<0.010), the estimated age slopes were -0.223, -0.080, and -0.183 ml/100g/min per year, respectively. No significant age-by-BP interactions were found for GM, WM or sGM CBF (Supp. Fig. 5A).

Participants who were overweight showed reduced cortical GM CBF compared to those with Normal BMI (β=-1.522, 95% CI [-2.978, -0.067], p=0.040); however, this result did not withstand correction for multiple comparisons (Fig. 2B). BMI effects on WM or sGM CBF did not survive correction for multiple comparisons and no age-by-BMI interactions were found (Supp. Fig. 5B).

No SES main effects on GM, WM or sGM survived correction for multiple comparisons. Low SES was associated with reduced WM CBF (β=-1.296, 95% CI [-2.433, -0.159], p=0.026) compared to those with high SES; however, this result did not withstand correction for multiple comparisons (Fig. 2C). Significant age-by-SES interactions were found between high and middle SES groups for GM (β=-0.147, 95% CI [-0.246, -0.048], p=0.004), WM (β=-0.114, 95% CI [-0.182, -0.045], p=0.001) and sGM CBF (β=-0.126, 95% CI [-0.208, -0.043], p=0.003), as well as between high and low SES for WM CBF (β=-0.107, 95% CI [-0.184, -0.030], p=0.007), and a trend-level age-by-SES interaction was observed for GM CBF between high and low SES groups (β=-0.112, 95% CI [-0.223, -0.001], p=0.048). Estimated age slopes for high, middle, and low SES groups for GM were −0.116, −0.263, and −0.228, for WM were -0.007, -0.121, -0.114, and for sGM CBF were -0.105, -0.230, -0.186 ml/100g/min per year, respectively (Supp. Fig. 5C).

### Cardiovascular risk and cerebral blood flow along the anterior cerebral artery

Differences in rACC CBF based on BP category were not statistically significant (Fig. 2D). Stage 2 hypertension was associated with reduced CBF in cACC (β=-5.909, 95% CI [-9.780, -2.039], p=0.003), and PCC (β=-6.698, 95% CI [-10.754, -2.641], p=0.001) compared to those with normal BP. No significant age-by-BP interactions were found (Supp. Fig. 6A).

Differences in rACC CBF based on BMI were not statistically significant (Fig. 2E). Obesity was associated with reduced CBF in PCC (β=-3.879, 95% CI [-7.624, -0.134], p=0.042), and ICC (β=-3.826, 95% CI [-7.328, -0.324], p=0.032) compared to those with normal BMI; however, these results did not withstand correction for multiple comparisons. Overweight participants showed reduced CBF in cACC (β=-5.386, 95% CI [-8.427, -2.345], p=0.0005), PCC (β=-4.031, 95% CI [-7.239, -0.824], p=0.014), and ICC (β=-4.702, 95% CI [-7.701, -1.703], p=0.002) compared to those with normal BMI. No significant age-by-BMI interactions were found (Supp. Fig. 6B).

Low SES was associated with reduced PCC CBF (β=-3.883, 95% CI [-7.495, -0.271], p=0.035) compared to high SES. Also, an age-by-SES interaction was found between high and middle SES for PCC CBF (β=-0.259, 95% CI [-0.476, -0.041], p=0.020) (Fig. 2F); however, these results did not survive correction for multiple comparisons. Differences in rACC, cACC, or ICC CBF based on SES were not statistically significant. No other age-by-SES interactions were found (Supp. Fig. 6C).

### Cardiovascular risk and cerebral blood flow along the posterior cerebral artery

Stage 1 hypertension was associated with reduced CBF in the FG (β=-3.380, 95% CI [-5.954, -0.807], p=0.010), and for Stage 2 hypertension in the FG (β=-5.518, 95% CI [-8.227, -2.808], p<0.0001) compared to those with normal BP. Nominal reductions in PHG CBF were associated with elevated BP (β=-3.462, 95% CI [-6.894, -0.030], p=0.048), Stage 1 hypertension (β=-3.073, 95% CI [-5.817, -0.330], p=0.028), and significant reductions were seen in those with Stage 2 hypertension (β=-5.578, 95% CI [-8.467, -2.689], p=0.0002) compared to those with normal BP (Fig. 2G). Differences in EC or ITG CBF based on blood pressure were not statistically significant. No other age-by-BP interactions were found (Supp. Fig. 7A).

Differences in EC or FG CBF based on BMI did not survive correction for multiple comparisons. Overweight participants showed reduced PHG CBF (β=-3.056, 95% CI [-5.320, -0.792], p=0.008), and obesity was associated with increased ITG CBF (β=3.635, 95% CI [0.741, 6.528], p=0.014) compared to those with normal BMI (Fig. 2H). Participants with obesity also showed a nominal increase in EC CBF (β=3.852, 95% CI [0.163, 7.542], p=0.041) relative to the Normal-BMI group; however, this result did not survive correction for multiple comparisons. No age-by-BMI interactions were found (Supp. Fig. 7B).

Low SES was associated with reduced EC CBF (β=-4.643, 95% CI [-8.181, -1.105], p=0.010), and ITG CBF (β=-4.145, 95% CI [-6.932, -1.358], p=0.004) (Fig. 2I). Middle SES was associated with reduced CBF in the EC (β=−3.505, 95% CI [-6.653, -0.357], p=0.0291), and low SES with reduced FG CBF (β=−2.484, 95% CI [−4.884, −0.084], p=0.043) compared to high SES; however, these results did not survive correction for multiple comparisons. Significant age-by-SES interactions between high and middle SES were found for EC (β=-0.400, 95% CI [-0.613, -0.186], p=0.0003), PHG (β=-0.214, 95% CI [-0.369, -0.060], p=0.007), FG (β=-0.251, 95% CI [-0.395, -0.106], p=0.0007), and ITG CBF (β=-0.243, 95% CI [-0.412, -0.075], p=0.005). Additionally, significant age-by-SES interactions between high and low SES were found for EC (β=-0.296, 95% CI [-0.536, -0.056], p=0.016), FG (β=-0.212, 95% CI [-0.375, -0.049], p=0.011), and ITG (β=-0.260, 95% CI [-0.449, -0.071], p=0.007). Estimated age slopes for high, middle, and low SES groups for EC were 0.000, -0.399, and -0.296, for PHG were 0.010, -0.205, and -0.051, for FG were -0.021, -0.271, and -0.232, and for ITG CBF were -0.028, -0.271, and -0.288 ml/100g/min per year, respectively (Supp. Fig. 7C).

Stage 1 hypertension was associated with reduced CBF in the LG (β=-5.967, 95% CI [-9.415, -2.519], p=0.0007), CAL (β=-6.220, 95% CI [-10.743, -1.697], p=0.0071), CUN (β=-5.280, 95% CI [-9.331, -1.228], p=0.011), and a nominal reduction was observed for LOC CBF (β=-4.472, 95% CI [-8.637, -0.306], p=0.035) compared to those with normal BP (Fig. 2J). Similarly, Stage 2 hypertension was associated with reduced CBF in the LG (β=-9.324, 95% CI [-12.955, -5.694], p<0.0001), CAL (β=-11.560, 95% CI [-16.323, -6.798], p<0.0001), CUN (β=-9.503, 95% CI [-13.769, -5.238], p<0.0001), and LOC (β=-6.285, 95% CI [-10.670, -1.898], p=0.005) compared to those with normal BP. No age-by-BP interactions were found (Supp. Fig. 8A).

Overweight participants showed reduced CBF in the LG (β=-4.708, 95% CI [-7.594, -1.822], p=0.001), CAL (β=-5.783, 95% CI [-9.555, -2.010], p=0.003), and CUN (β=-5.416, 95% CI [-8.792, -2.040], p=0.002) compared to the normal BMI group (Fig. 2K). Additionally, participants with obesity showed reduced CBF in CAL (β=-6.610, 95% CI [-11.014, -2.206], p=0.003), CUN (β=-5.470, 95% CI [-9.412, -1.528], p=0.007) compared to the normal BMI group. Differences in LOC CBF based on BMI were not statistically significant. No age-by-BMI interactions were found (second column of Supp. Fig. 8B).

No SES main effects on LG, CAL, CUN and LOC CBF survived correction for multiple comparisons (Fig. 2L). Significant age-by-SES interactions between high and middle SES were found for the LG (β=-0.252, 95% CI [-0.449, -0.055], p=0.012) and LOC (β=-0.302, 95% CI [-0.537, -0.068], p=0.012), and nominal age-by-SES interactions were observed for CAL (β=-0.268, 95% CI [-0.526, -0.011], p=0.041) and CUN (β=-0.244, 95% CI [-0.475, -0.014], p=0.038) regions. Estimated age slopes for the high, middle, and low SES groups for the LG were −0.128, −0.380, and −0.286, for the CAL were -0.491, -0.759, and -0.660, for the CUN were -0.278, -0.523, and -0.467, and for the LOC were -0.190, -0.492, and -0.390 ml/100g/min per year, respectively (Supp. Fig. 8C).

### Cardiovascular risk and arterial transit time in global tissue types

Reduced arterial transit time (ATT) was observed with elevated BP in GM (β=-0.056, 95% CI [-0.096, -0.015], p=0.008), and were nominally significant for WM (β=-0.042, 95% CI [-0.079, -0.005], p=0.028). Differences in sGM ATT were not significant (Fig. 3A). GM, WM and sGM showed a strong association with age (p<0.0001); the estimated age slopes were 0.006, 0.004, and 0.007 seconds per year, respectively. No significant age-by-BP interactions were found (Supp. Fig. 9A).

Overweight participants showed increased GM ATT (β=0.035, 95% CI [0.008, 0.062], p=0.010), WM (β=0.036, 95% CI [0.011, 0.060], p=0.004) and increased sGM ATT (β=0.046, 95% CI [0.021, 0.072], p=0.0004)(Fig. 3B) compared to those with normal BMI. Additionally, obesity was associated with increased GM (β=0.045, 95% CI [0.013, 0.076], p=0.005), WM (β=0.043, 95% CI [0.015, 0.072], p=0.003), and sGM ATT (β=0.075, 95% CI [0.045, 0.104], p<0.0001) compared to those with normal BMI. No significant age-by-BMI interactions were found (see second column of Supp. Fig. 9).

No SES main effects for GM, WM and sGM ATT were statistically significant (Fig. 3C), and no age-by-SES interactions were found (Supp. Fig. 9C).

### Cardiovascular risk on arterial transit time along the anterior cerebral artery

Participants with elevated BP showed reduced ATT to the rACC (β=-0.123, 95% CI [-0.200, -0.047], p=0.002), cACC (β=-0.146, 95% CI [-0.217, -0.075], p<0.0001), and PCC (β=-0.102, 95% CI [-0.168, -0.036], p=0.002) compared to those with normal BP (Fig. 3D). Differences in ICC based on BP category were not statistically significant.

An age-by-BP interaction was observed between Stage 2 hypertension and Normal-BP groups in rACC ATT (β=-0.005, 95% CI [-0.010, -0.001], p=0.011) (Supp. Fig. 10A). No other age-by-BP interactions were found.

Overweight participants showed increased ATT in the rACC (β=0.065, 95% CI [0.015, 0.115], p=0.011), cACC (β=0.076, 95% CI [0.029, 0.123], p=0.002) and participants with obesity showed increased ATT in the rACC (β=0.077, 95% CI [0.018, 0.135], p=0.011), cACC (β=0.073, 95% CI [0.018, 0.128], p=0.009) and nominal increases in ATT to the ICC (β=0.060, 95% CI [0.009, 0.111], p=0.020)(Fig. 3E). Differences in PCC based on BMI were not statistically significant. No age-by-BMI interactions were found (Supp. Fig. 10B).

Low SES was associated with increased ATT in the rACC (β=0.069, 95% CI [0.012, 0.126], p=0.017), and the cACC (β=0.062, 95% CI [0.009, 0.115], p=0.023), compared to those with high SES; however these results did not survive correction for multiple comparisons (Fig. 3F). No SES main effects on PCC and ICC survived correction for multiple comparisons. No age-by-SES interactions were found (Supp. Fig. 10C).

### Cardiovascular risk and arterial transit time along the posterior cerebral artery

Stage 2 hypertension was associated with increased ATT in EC (β=0.098, 95% CI [0.038, 0.157], p=0.001) compared to the normal-BP group. Elevated BP was associated with reduced ATT in the ITG (β=-0.057, 95% CI [-0.110, -0.004], p=0.035); however, this result did not survive correction for multiple comparisons (Fig. 3G). Differences in PHG or FG based on BP were not statistically significant. No age-by-BP interactions were found (Supp. Fig. 11A).

Overweight participants showed increased ATT in EC (β=0.056, 95% CI [0.009, 0.103], p=0.019); however, this result did not survive correction for multiple comparisons (Fig. 3H). Obesity was associated with increased ATT in the EC (β=0.099, 95% CI [0.045, 0.154], p=0.0004), PHG (β=0.080, 95% CI [0.040, 0.121], p=0.0001), and ITG (β=0.064, 95% CI [0.023, 0.104], p=0.002), and a nominal increase in ATT for the FG (β=0.043, 95% CI [0.005, 0.081], p=0.025) compared to those with normal BMI. No other age-by-BMI interactions were found (Supp. Fig. 11B).

Low SES showed increased ITG ATT (β=0.058, 95% CI [0.019, 0.097], p=0.004) and a nominal increase in ATT for the FG (β=0.041, 95% CI [0.004, 0.077], p=0.029) compared to high SES (Fig. 3I). Differences in EC and PHG based on SES were not statistically significant and no age-by-SES interactions were found (Supp. Fig. 11C).

Elevated BP was associated with lower ATT in LG (β=-0.067, 95% CI [-0.128, -0.006], p=0.032), CAL (β=-0.093, 95% CI [-0.167, -0.020], p=0.013), CUN (β=-0.081, 95% CI [-0.148, -0.014], p=0.018), and LOC (β=-0.083, 95% CI [-0.150, -0.017], p=0.014) compared to normal BP; however, LG and CUN ATT results did not survive correction for multiple comparisons (Fig. 3J). A trend-level age-by-BP interaction between Normal-BP and Stage 1 hypertension groups was observed for CUN ATT (β=0.004, 95% CI [0.001, 0.007], p=0.043). No other age-by-BP interactions were found (Supp. Fig. 12A).

No BMI effects on CAL, CUN, or LOC ATT remained significant after correction for multiple comparisons. Obesity was nominally associated with increased LG ATT (β=0.048, 95% CI [0.001, 0.095], p=0.047); however, this result did not survive correction for multiple comparisons. Additionally, a nominal effect of SES was observed in low-versus-high SES groups for LOC ATT (β=0.053, 95% CI [0.004, 0.103], p=0.035) (Fig. 3K & L). No significant age-by-BMI or -by-SES interactions were found (Supp. Fig. 12B & C).

## Discussion

The present study examined whether cardiovascular risk factors -BP, BMI, and SES were associated with structural and hemodynamic measures of brain health within an arterial-anatomical framework. Three principal findings emerged. First, BP showed the broadest pattern of associations, including steeper negative cross-sectional age associations and lower regional CBF across anterior and posterior arterial territories. Second, higher BMI was associated with prolonged ATT, and some significant regionally heterogeneous CBF differences. And third, higher SES was associated with more favorable age-related CBF patterns. These findings suggest partially differing structural and hemodynamic association patterns across cardiovascular and socioeconomic exposures. Finally, we show that regional variation was not consistently explained by position along arterial branches. Partial support for a distal vulnerability hypothesis was seen in regions along the anterior cerebral artery, but this was not necessarily the case for regions along the posterior cerebral arterial branches.

These findings extend our prior work demonstrating that age-related structural differences align with arterial flow territories ^16^. The present study adds evidence that exposure-related risks were associated with specific measures of brain structure and hemodynamics, revealing distinct patterns that align with vascular anatomy and vulnerability. Structural differences, reduced tissue perfusion, and delayed arterial arrival help capture different aspects of brain vulnerability. Their complementary assessment provides a more complete characterization than any single measure, although we acknowledge the observed association profiles do not establish independent biological pathways.

### Blood pressure, cerebral perfusion, and structural age associations

BP was the factor most consistently associated with regional CBF and with steeper cross-sectional age associations for selected structural measures. Compared with normal BP, Stage 2 hypertension was associated with lower CBF in the caudal anterior, posterior, and isthmus cingulate cortices; Stage 1 hypertension was also associated with lower CBF in the isthmus cingulate cortex. BP-related CBF differences were also evident in posterior cerebral artery territories, including the parahippocampal, fusiform, lingual, pericalcarine, cuneus, and lateral occipital cortices. This broad regional pattern suggests that hypertension is associated with differences in resting tissue perfusion across multiple vascular territories. These findings are consistent with prior HCP-A work linking higher mean arterial pressure to lower global and regional CBF ^42^. In the present analyses, regional associations were more prominent than differences in global tissue averages, suggesting that averaging across large tissue compartments may not reflect local heterogeneity.

BP was also associated with steeper cross-sectional age-related differences in selected structural measures. Stage 2 hypertension was associated with steeper negative age associations for thickness in posterior cingulate, isthmus cingulate, parahippocampal, fusiform, and lateral occipital cortices. Many of these same regions additionally showed both lower CBF and steeper structural age associations in individuals with hypertension compared to those with normal BP. This anatomical overlap identifies regions in which hemodynamic and structural correlates of BP converge and motivates their joint investigation. However, it cannot yet be claimed whether associations with BP demonstrate that lower CBF accounts for the structural findings. Analyses directly relating regional CBF to thickness, followed by longitudinal assessment, are needed to establish whether these measures covary and whether their changes are temporally related.

The overall BP profile is biologically plausible. Elevated BP has been linked to vascular remodeling, arterial stiffening, endothelial dysfunction, impaired autoregulation, and microvascular injury, each of which may alter cerebral perfusion and compromise the conditions needed to sustain neural tissue over time ^44–47^ The above mechanisms provide possible explanations for our findings but none were directly measured. Moreover, a single BP measurement obtained during a study visit cannot characterize cumulative exposure or distinguish untreated hypertension from hypertension modified by treatment. Longitudinal work incorporating repeated MRI, vascular-reactivity measures, medication history, and repeated BP assessments will be important for evaluating these possibilities.

### BMI and vascular transit dynamics

Higher BMI demonstrated a different hemodynamic profile. Overweight and obesity were associated with longer ATT across cortical gray matter, white matter, and subcortical gray matter, with additional regional associations across cingulate and temporal regions. Among participants with obesity, significant regional ATT associations included the entorhinal, parahippocampal, and inferior temporal cortices. This global pattern is consistent with previous multi-delay ASL research relating greater BMI to delayed arterial arrival and reduced cerebral perfusion in healthy older adults ^83^. These findings extend previous work by characterizing these associations across a broader adult age range and with a more specific focus on vascularly-informed cortical anatomy. Moreover, overweight participants had lower CBF in the caudal anterior cingulate, posterior cingulate, isthmus cingulate, parahippocampal, lingual, pericalcarine, and cuneus regions, and obesity was associated with lower CBF in the pericalcarine and cuneus cortices of the posterior arterial branch. Taken together, the regional distribution of CBF paired with ATT findings is particularly informative. Lower CBF in pericalcarine and cuneus regions occurred without detectable BMI-related ATT differences, while obesity-related increases in ATT in the entorhinal and parahippocampal cortices was not accompanied by significant CBF reductions in these regions. These regional patterns suggest that differences in tissue perfusion and arterial arrival timing need not occur together. A formal comparison across these measures would be required to establish the strength of this dissociation. Overall, the BMI findings emphasize the value of assessing vascular transit and tissue perfusion alongside structural MRI, which may help identify a physiological dimension of BMI-related variation that would be incompletely characterized by structural imaging alone.

### SES and brain perfusion

SES showed a third, partially differing pattern. Low SES was associated with lower global gray-matter volume relative to high SES, while the principal hemodynamic findings involved steeper negative cross-sectional CBF–age associations in middle or low SES groups compared to the high SES group. Higher SES was generally associated with flatter CBF–age slopes across cortical gray matter, white matter, subcortical gray matter and across most regions supplied by both posterior cerebral arterial branches including entorhinal, parahippocampal, fusiform, inferior temporal, lingual and lateral occipital cortices. This pattern suggests that socioeconomic circumstances may be relevant to how cerebral perfusion is maintained across adulthood, that is supportive at high SES, but not at low or middle SES.

SES should not be conceptualized as a direct biological exposure. Rather, it likely indexes multiple, cumulative, and socially patterned determinants of health, including differences in cardiovascular and metabolic risk, healthcare access, chronic stress, environmental exposures, nutrition, physical activity opportunities, neighborhood context, and other resources relevant to disease prevention and management ^52,59–62^. These influences may accumulate across the life course and shape both earlier brain development and later health. Differing SES, BP, and BMI association patterns do not demonstrate that socioeconomic influences operate independently of cardiovascular exposures, but investigations in parallel may provide insight for social vs biological indices that drive vascular and age-related change. Analyses accounting for their interrelationships, using detailed socioeconomic histories, are needed to distinguish shared from distinct associations. The distribution of the CBF findings in inferior medial cortices also motivates future investigation for the effect on memory, cognition and other functional outcomes.

### Vascular-topography framework

While findings were compatible with some aspects of the distal-vulnerability hypothesis, particularly along the anterior branch, they did not establish a general proximal-to-distal gradient that was uniform across branches. Regions along the anterior cerebral branch on average displayed reduced thickness, and increased ATT moving distally. In particular, BP-related differences in thickness–age CBF-age associations were observed in more distal posterior and isthmus cingulate cortical regions, that were not observed in the more proximal rostral and caudal anterior cingulate regions.

The associations did not follow a consistent monotonic proximal-to-distal gradient. This heterogeneity helps define the limits of arterial ordering as an explanation of regional vulnerability. Our results are descriptive and significance in one region and its absence in another do not establish that the associations differ between regions. Direct comparisons of exposure effects and age interactions across regional positions are needed to test greater distal susceptibility. Moreover, vulnerability patterns may also depend on other aspects of vascular health or local metabolic demand. Distinguishing these possibilities would require direct physiological measurements and comparisons with alternative anatomical or functional frameworks.

### Limitations and future directions

This study should be interpreted in light of several limitations. First, the cross-sectional design precludes inferences about within-person change, temporal ordering, and causality. Age-by-risk interactions should therefore be interpreted as differences in cross-sectional age associations, not as direct evidence of accelerated longitudinal decline. Cohort differences, selective participation, and survival may contribute to the observed age patterns, and linear age models may not fully capture relationships across the broad age range ^26,84,85^. Second, we previously identified an unexpected association between estimated total intracranial volume and age in the HCP-Aging dataset and implemented an adjustment to mitigate this effect ^16,35^. Third, age-related changes in vascular physiology and tissue composition may alter the contrast properties of T1-weighted and ASL images, potentially affecting MRI-derived estimates^86^. It is also true that partial-volume effects, registration accuracy, and regional measurement reliability may contribute to apparent differences between structural and hemodynamic patterns; however, this is the case for all aging neuroimaging datasets. Fourth, categorical BP, BMI, and SES measures provide limited information about exposure duration, variability, and life-course history. BMI does not distinguish fat from lean mass or characterize fat distribution, metabolic status, or weight history. Moreover, other cardiovascular and metabolic indices including antihypertensive medication use, glycemic status, lipid measures, smoking, diet, physical activity, sleep, clinical vascular disease, or the multiple components of SES were not used. Models incorporating available treatment information and co-occurring exposures would help assess the robustness and specificity of the observed associations. Fifth, the relatively healthy HCP-Aging cohort also limits generalizability to individuals with more severe vascular disease, cognitive impairment, or neurodegenerative disorders. Sixth, atlas-defined ordering of cortical regions should be interpreted as an anatomically informed approximation of vascular organization. Individualized maps of arterial territories and direct measures of vascular reserve will be necessary to most accurately define arterial boundaries ^11,15^.

Future longitudinal, precision-imaging studies should integrate repeated structural and ASL MRI, cognitive outcomes, direct measures of arterial anatomy, cerebrovascular reactivity, arterial stiffness, and richer assessments of cardiometabolic and socioeconomic exposures. Particularly informative analyses would examine whether within-region changes in CBF or ATT accompany subsequent structural change, whether anatomical position modifies those relationships, and whether the resulting patterns predict cognitive outcomes beyond conventional risk factors. Such studies would establish whether the regional associations identified here have value for understanding mechanisms, monitoring brain health, or identifying individuals at increased risk.

## Conclusions

In conclusion, BP, BMI, and SES were associated with partially differing patterns of brain structure and hemodynamics across adulthood. BP showed the broadest pattern of lower regional CBF and steeper negative cross-sectional age associations. Higher BMI was most consistently associated with prolonged ATT. And higher SES was associated with more favorable age-related thickness and CBF patterns. By integrating structural MRI, CBF, and ATT within an arterial-topography framework, this study highlights the complementary information provided by measures of tissue structure, blood flow, and arterial transit time when characterizing cardiovascular and socioeconomic correlates of brain aging.

Distal vulnerability may serve as a hypothesis to explain associated patterns and age-related decline in regions supported by the anterior cerebral artery; however, these patterns were not observed across all arterial branches. These findings motivate further evaluation of vascular organization alongside other anatomical and physiological contributors to regional susceptibility. Longitudinal studies using individualized vascular-territory maps and direct measures of vascular function are now needed to clarify temporal relationships among perfusion, transit time, and structural change, and determine whether these patterns predict subsequent cognitive or clinical outcomes.

## Table and Figure Legends

**Supplementary Data Table 1.** Associations between blood pressure and brain estimates.

**Supplementary Data Table 2.** Associations between body mass and brain estimates.

**Supplementary Data Table 3.** Associations between socioeconomic status and brain estimates.

**Supp. Fig. 1.**
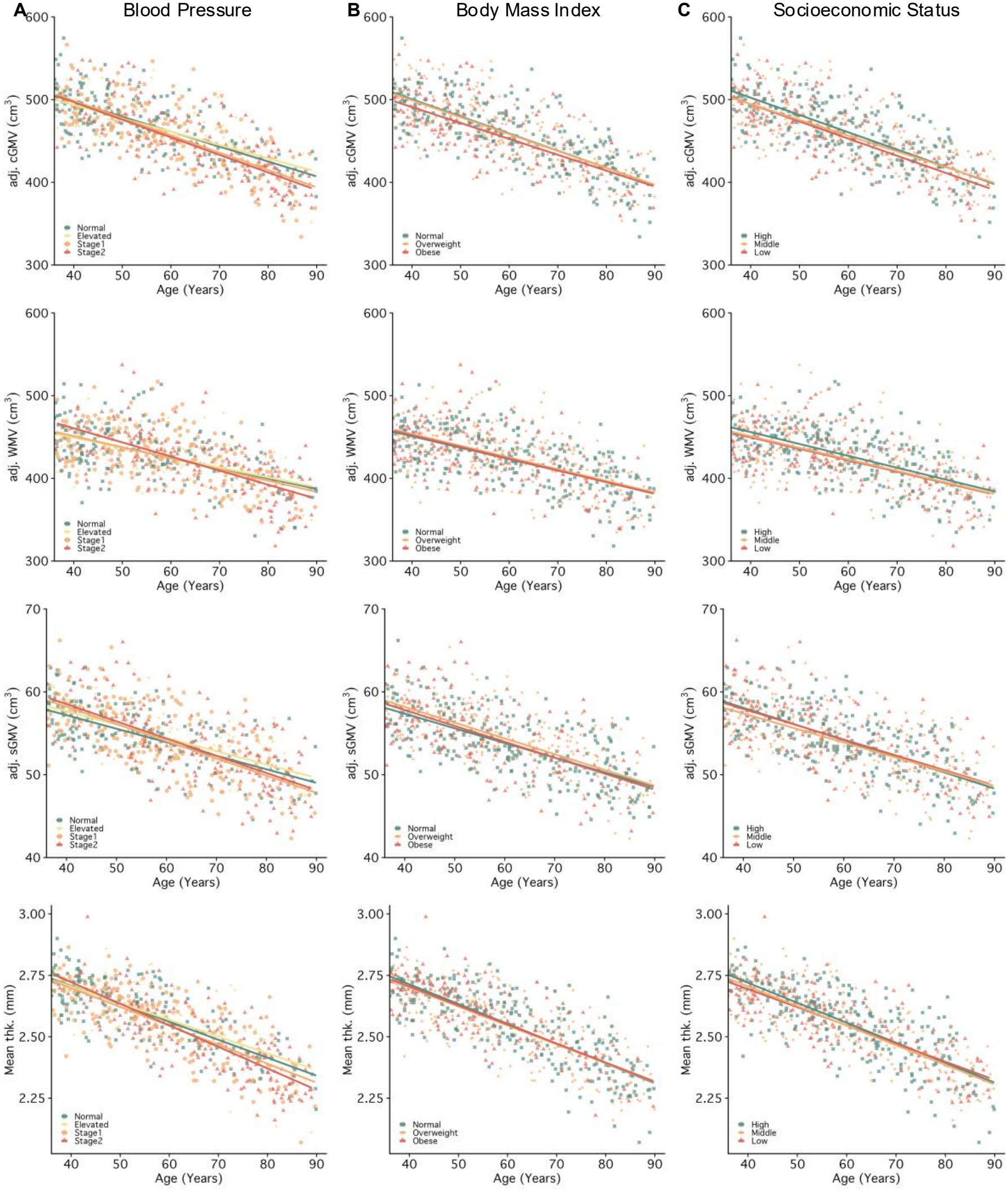
Cardiovascular risk factor effects on age-volume associations from global tissues. Cardiovascular risk of (A) blood pressure, (B) body mass index and (C) socioeconomic status are displayed column and global cortical gray matter (GM), white matter (WM), subcortical gray matter (sGM) and mean cortical thickness are displayed by row. Volumes have been adjusted for head size. Each plot displays the association between age and brain measure as categorized by high and low cardiovascular risk.

**Supp. Fig. 2.**
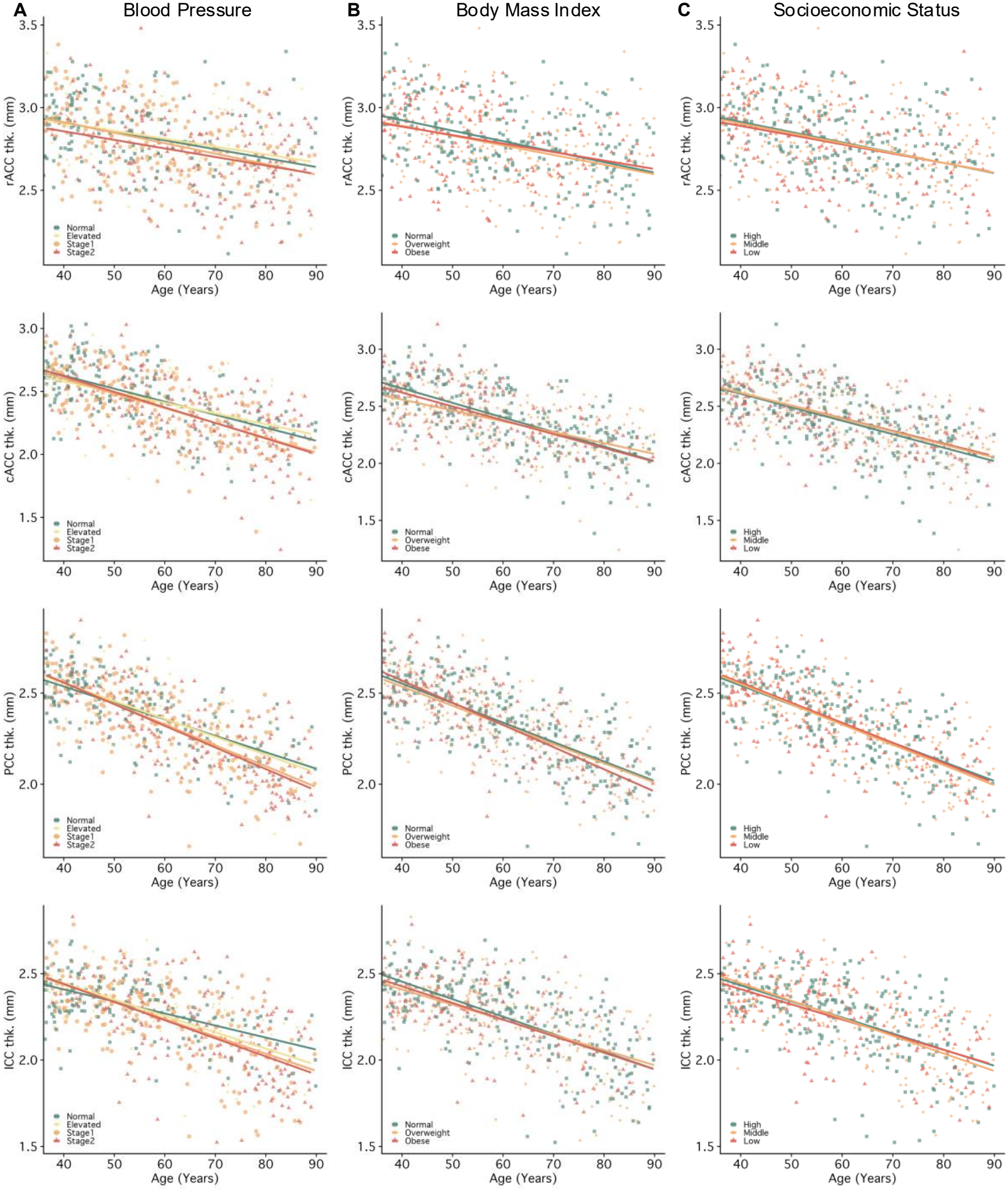
Cardiovascular risk factor effects on age-thickness associations from regions supplied by the anterior cerebral artery. Cardiovascular risk of (A) blood pressure, (B) body mass index and (C) socioeconomic status are displayed column and rostral anterior cingulate (rACC), caudal anterior cingulate (cACC), posterior cingulate (PCC), and isthmus cingulate cortical (ICC) thickness are displayed by row.

**Supp. Fig. 3.**
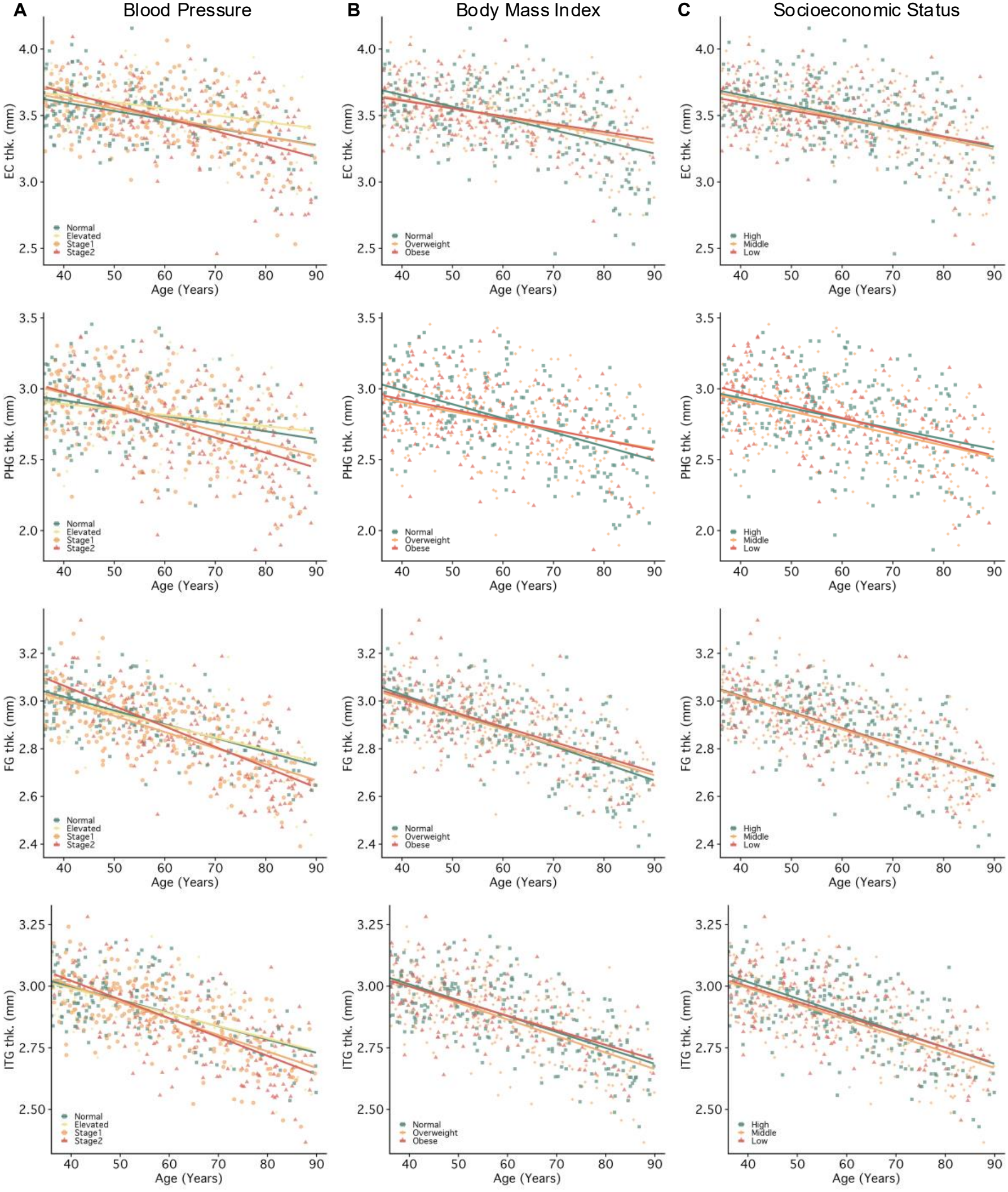
Cardiovascular risk factor effects on age-thickness associations from regions supplied by the posterior cerebral artery, moving inferiorly. Cardiovascular risk of (A) blood pressure, (B) body mass index and (C) socioeconomic status are displayed column and fusiform gyrus (FG), and parahippocampal gyrus (PHG), entorhinal cortex (EC), and inferior temporal gyrus (ITG) thickness are displayed by row.

**Supp. Fig. 4.**
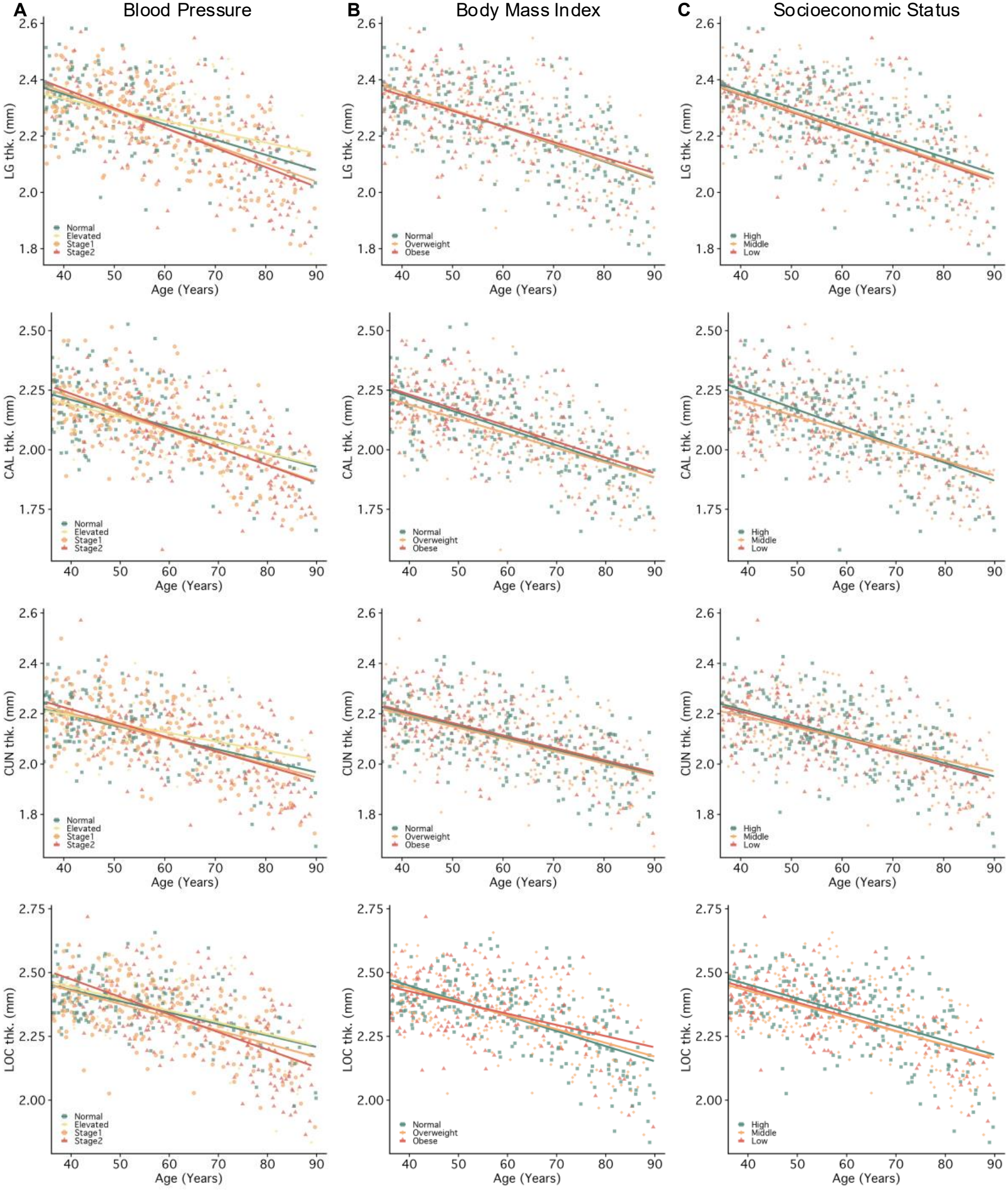
Cardiovascular risk factor effects on age-thickness associations from regions supplied by the posterior cerebral artery, moving posteriorly. Cardiovascular risk of (A) blood pressure, (B) body mass index and (C) socioeconomic status are displayed column and lingual gyrus (LG), and pericalcarine sulcus (CAL), cuneus (CUN), and lateral occipital cortical (LOC) thickness are displayed by row.

**Supp. Fig. 5.**
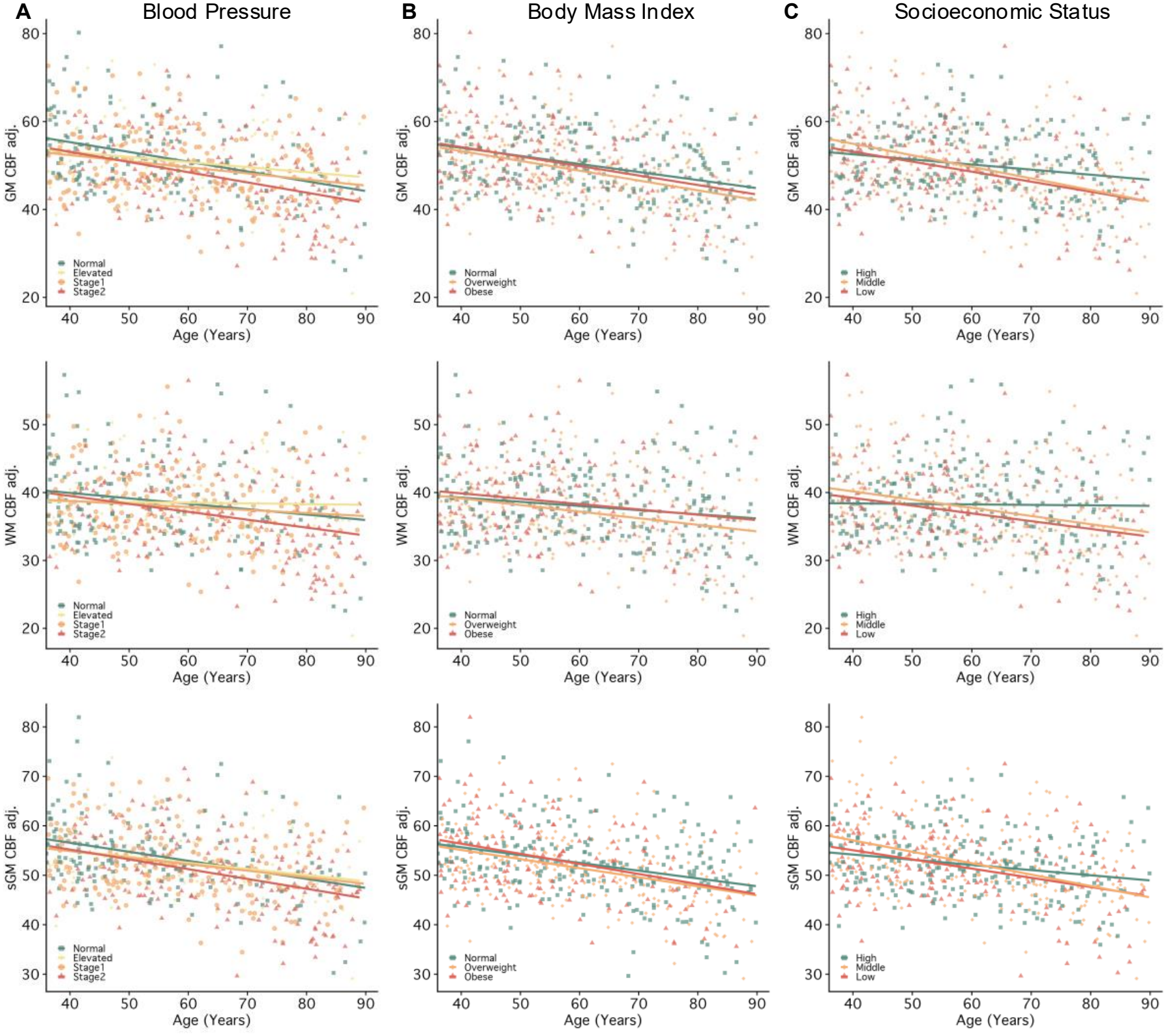
Cardiovascular risk factor effects on age-CBF associations from global tissues. Cardiovascular risk of (A) blood pressure, (B) body mass index and (C) socioeconomic status are displayed column and cerebral blood flow from cortical gray matter (GM), white matter (WM), and subcortical gray matter (sGM) are displayed by row. Each plot displays the association between age and brain measure as categorized by high and low cardiovascular risk.

**Supp. Fig. 6.**
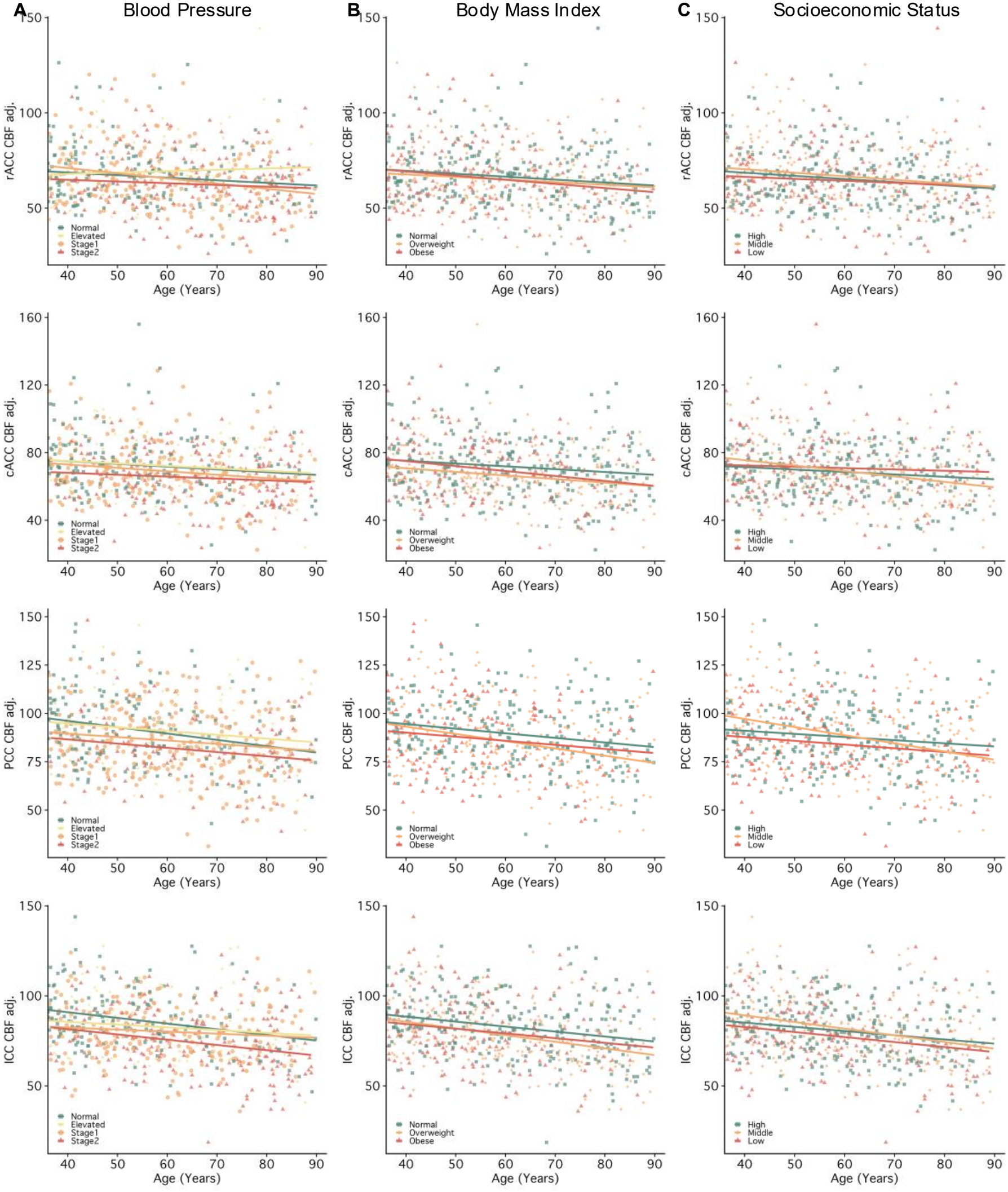
Cardiovascular risk factor effects on age-CBF associations from regions supplied by the anterior cerebral artery. Cardiovascular risk of (A) blood pressure, (B) body mass index and (C) socioeconomic status are displayed column and caudal anterior cingulate (cACC), posterior cingulate (PCC), and isthmus cingulate cortical (ICC) CBF are displayed by row.

**Supp. Fig. 7.**
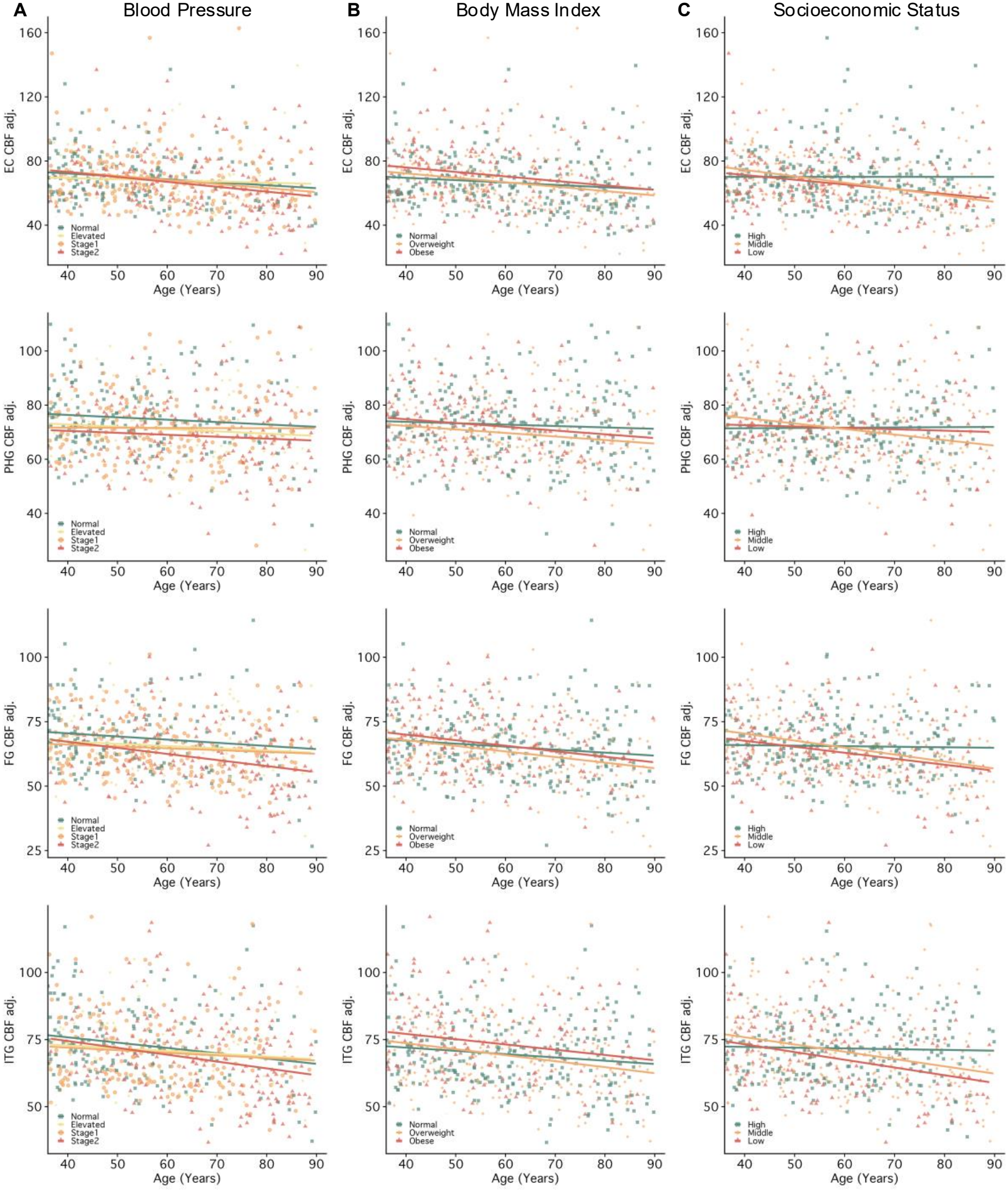
Cardiovascular risk factor effects on age-CBF associations from regions supplied by the posterior cerebral artery, moving inferiorly. Cardiovascular risk of (A) blood pressure, (B) body mass index and (C) socioeconomic status are displayed column and fusiform gyrus (FG), and parahippocampal gyrus (PHG), entorhinal cortex (EC), and inferior temporal gyrus (ITG) CBF are displayed by row.

**Supp. Fig. 8.**
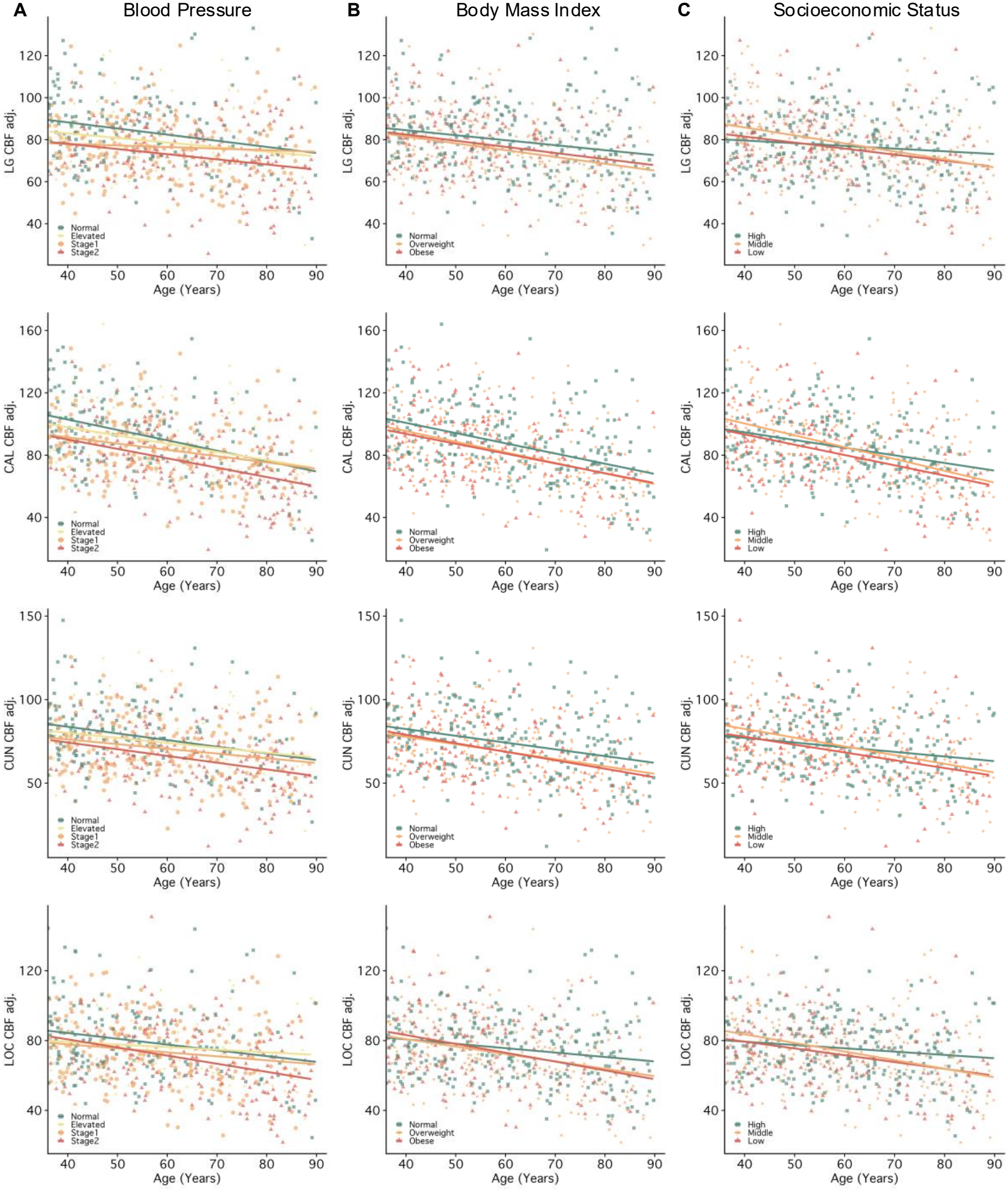
Cardiovascular risk factor effects on age-CBF associations from regions supplied by the posterior cerebral artery, moving posteriorly. Cardiovascular risk of (A) blood pressure, (B) body mass index and (C) socioeconomic status are displayed column and average lingual gyrus (LG), and pericalcarine sulcus (CAL), cuneus (CUN), and lateral occipital cortical (LOC) CBF are displayed by row.

**Supp. Fig. 9.**
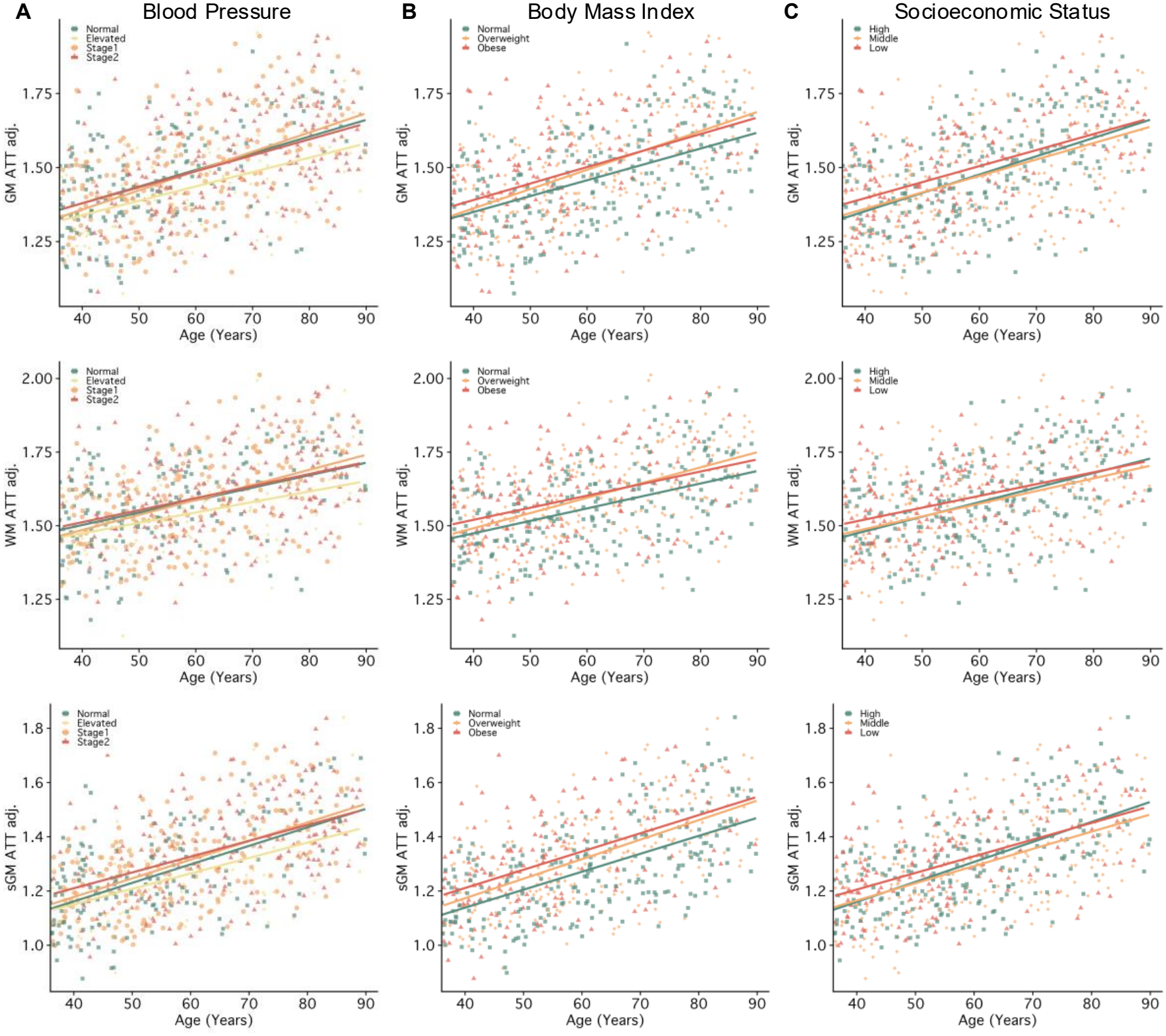
Cardiovascular risk factor effects on age-ATT associations from global tissues. Cardiovascular risk of (A) blood pressure, (B) body mass index and (C) socioeconomic status are displayed column and arterial transit time from cortical gray matter (GM), white matter (WM), and subcortical gray matter (sGM) are displayed by row. Each plot displays the association between age and brain measure as categorized by high and low cardiovascular risk.

**Supp. Fig. 10.**
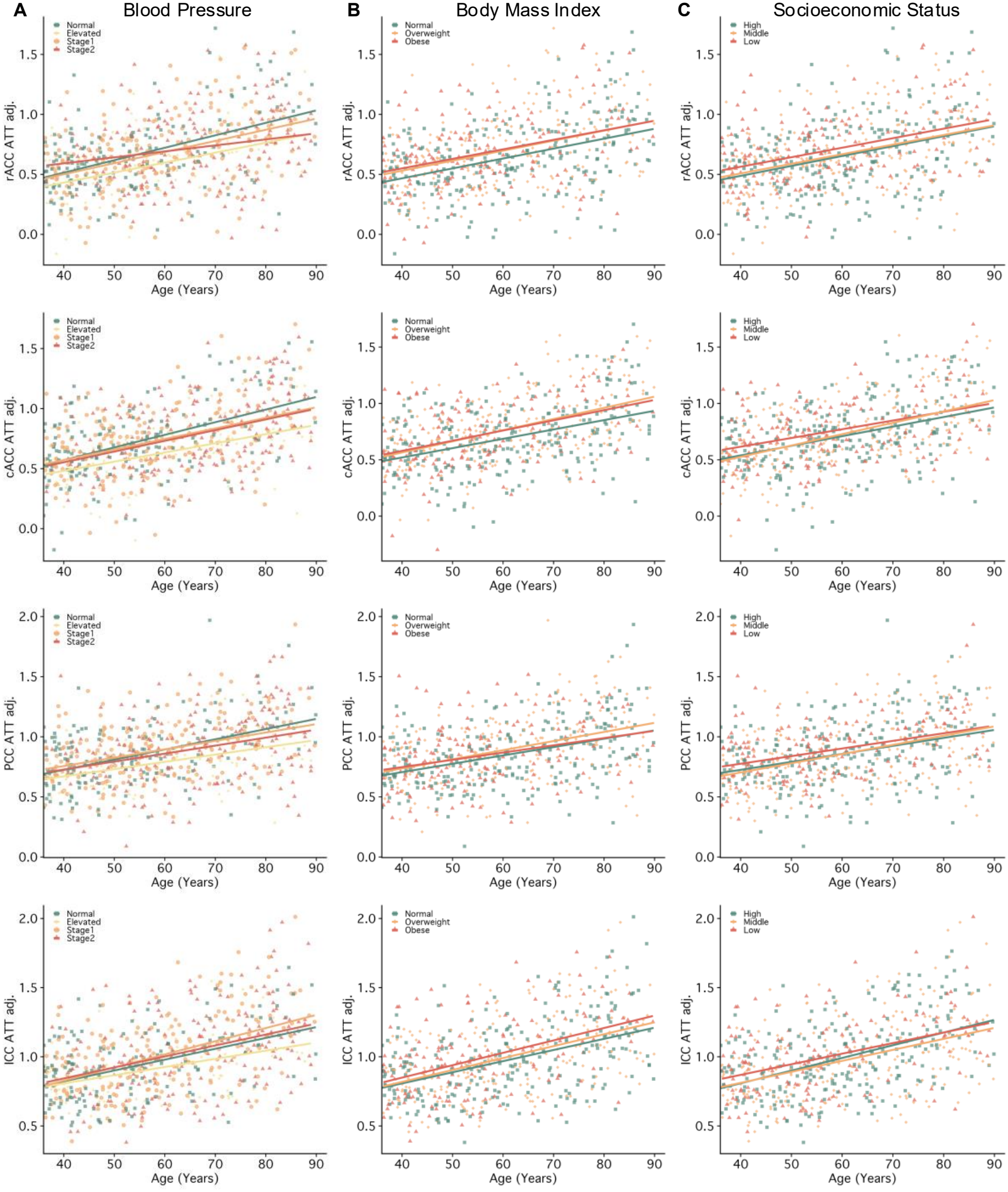
Cardiovascular risk factors of age-ATT associations from regions supplied by the anterior cerebral artery. Cardiovascular risk of (A) blood pressure, (B) body mass index and (C) socioeconomic status are displayed column and ATT from caudal anterior cingulate (cACC), posterior cingulate (PCC), and isthmus cingulate (ICC) cortices are displayed by row.

**Supp. Fig. 11.**
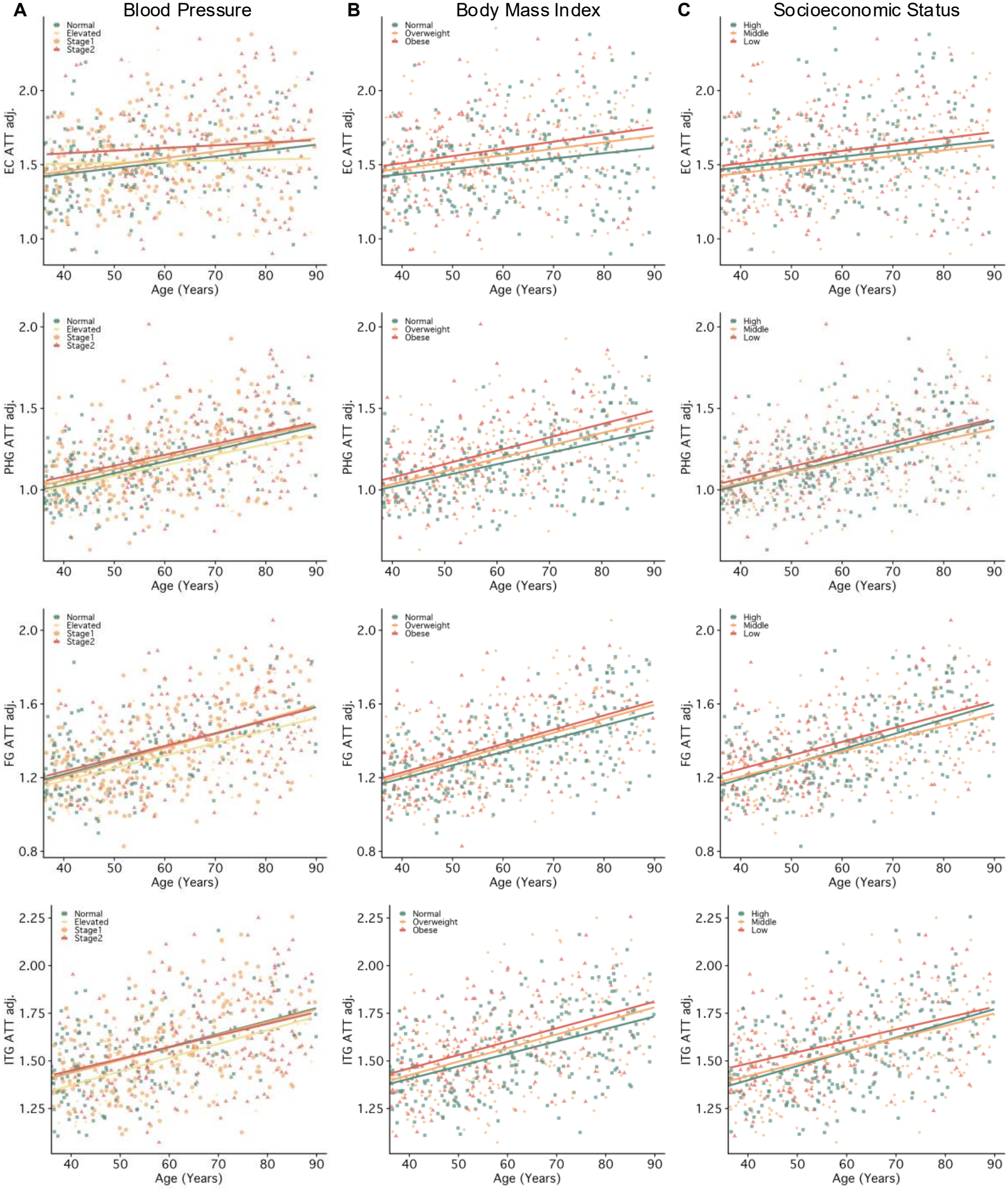
Cardiovascular risk factors of age-ATT associations from regions supplied by the posterior cerebral artery, moving inferiorly. Cardiovascular risk of (A) blood pressure, (B) body mass index and (C) socioeconomic status are displayed column and fusiform gyrus (FG), and parahippocampal gyrus (PHG), entorhinal cortex (EC), and inferior temporal gyrus (ITG) ATT are displayed by row.

**Supp. Fig. 12.**
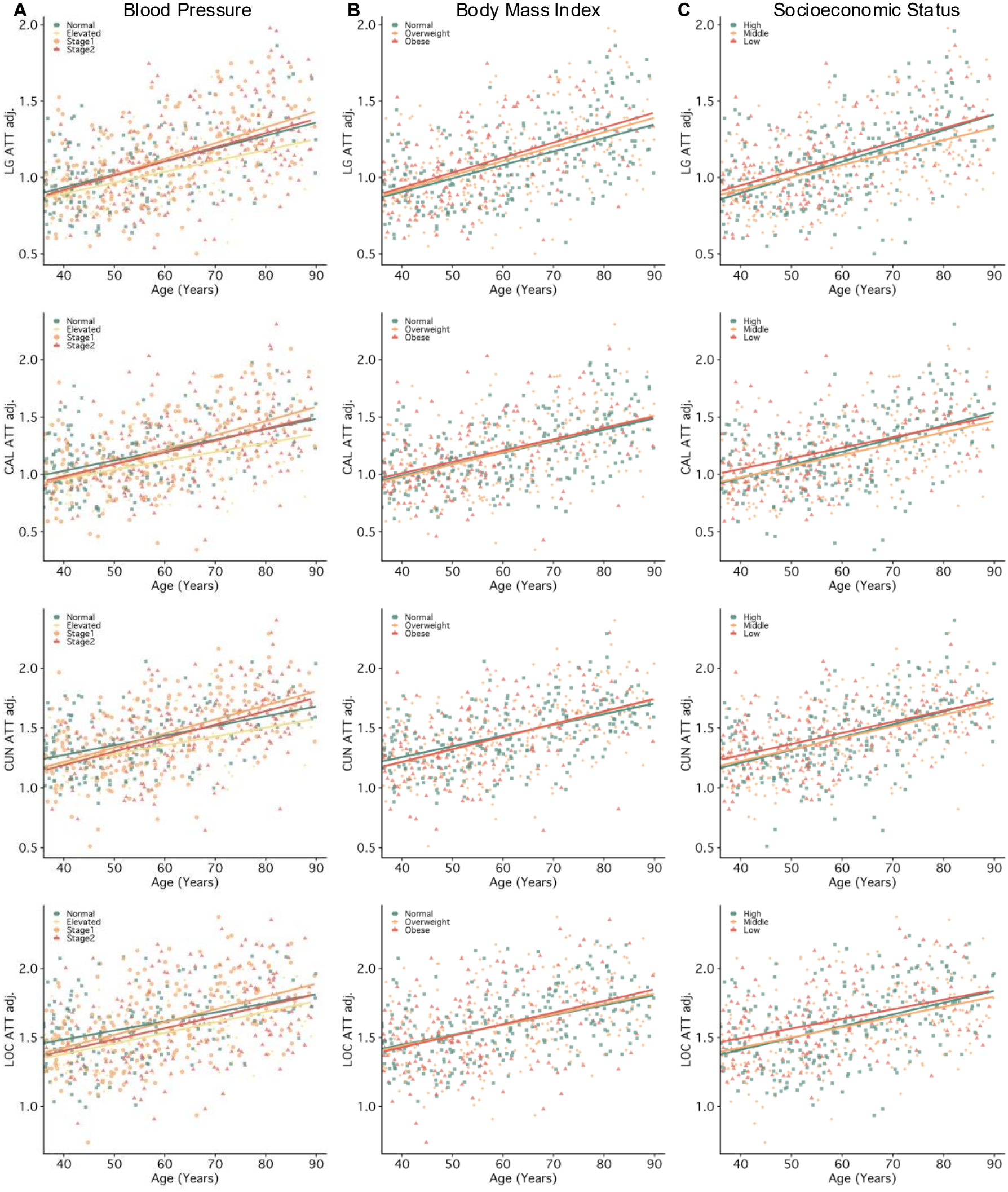
Cardiovascular risk factors of age-ATT associations from regions supplied by the posterior cerebral artery, moving posteriorly. Cardiovascular risk of (A) blood pressure, (B) body mass index and (C) socioeconomic status are displayed column and ATT of lingual gyrus (LG), and pericalcarine sulcus (CAL), cuneus (CUN), and lateral occipital cortical (LOC) are displayed by row.

## Acknowledgements and Funding Statement

Research reported in this publication was supported by the National Institute On Aging of the National Institutes of Health under NIH-NIDCD K23DC019179, a pilot award grant (PI: Eshghi) from the Massachusetts AI and Technology Center for Connected Care in Aging and Alzheimer’s Disease (NIH-NIA P30AG073107 parent award); NIH-NIA 1R15AG101712-01 (PI: Eshghi). We thank John Jacoby for his role in optimization of HCP ASL data processing.

## Author contributions

L.C.H. had a major role in study conceptualization, data analyses, interpretation of the findings, visualization, and writing of the manuscript. M.E. had a major role in study conceptualization, interpretation of the findings, manuscript preparation and provided feedback. All authors contributed to the article and approved the submitted version.

## Data Availability

Atlas-based estimates of brain structure derived from the Lifespan Human Connectome Project in Aging (HCP A) data and used in this study are available in the Brain Analysis Library of Spatial maps and Atlases (BALSA). Access to individual level HCP A imaging and behavioral data is available to qualified investigators from the Human Connectome Project repository (https://www.humanconnectome.org) under the HCP data use terms and cannot be publicly redistributed by the authors. Analysis scripts and code are available from the corresponding author upon request.

